# Physical access to health care and children’s vulnerability to prenatal hydroclimatic exposure: a multicountry geospatial analysis of undernutrition in sub-Saharan Africa

**DOI:** 10.64898/2026.12.17.26370743

**Authors:** Christoph Strupat, Julia Mink, Paula von Haaren, Bruno Sunguya, Wafaie W Fawzi, Adom Manu, Saloshni Naidoo, Till Bärnighausen

## Abstract

**Background:** Climate change threatens child nutrition, particularly in rural sub-Saharan Africa, where exposure to hydroclimatic shocks is high and access to health care remains limited. Although adverse climatic conditions during pregnancy can have lasting consequences for child health, little is known about the role of health systems in reducing these risks. We examine whether physical access to health care modifies associations between prenatal hydroclimatic exposure and child undernutrition, highlighting its potential role in climate adaptation.

**Methods:** We conducted a retrospective, geospatial analysis combining georeferenced Demographic and Health Survey (DHS) data with high-resolution Standardized Precipitation-Evapotranspiration Index (SPEI) data and gridded estimates of travel time to the nearest health facility in sub-Saharan Africa. DHS cluster coordinates were spatially linked to SPEI data at 0.05 degree resolution and to travel time estimates at 1 km resolution, allowing cluster-level assignment of prenatal exposure and health care access measures. Prenatal SPEI was measured over the nine months ending in the month of birth and classified into quintiles, with the middle quintile closest to the local historical norm serving as the reference. The main analytic sample comprised 189,949 children aged 0-59 months from rural households in 28 sub-Saharan African countries. Outcomes were wasting and stunting, defined using WHO Child Growth Standards (z scores below −2). Age-specific linear probability models compared birth cohorts within clusters to estimate associations between prenatal hydroclimatic exposure and child undernutrition. The models included cluster-by-survey-wave and country-by-birth-month-year fixed effects to account for time-invariant local characteristics, common national shocks and seasonality. Interactions between SPEI quintiles and log travel time assessed whether these associations varied with physical access to health care.

**Findings:** At ages 0-12 months, the driest and second driest quintiles were associated with 2.43 (95% CI 0.62 to 4.24) and 1.49 (0.05 to 2.92) percentage point higher wasting probabilities. At ages 13-36 months, the second driest and second wettest quintiles were associated with 1.31 (0.07 to 2.55) and 1.28 (0.03 to 2.54) percentage point higher stunting probabilities. Associations among children older than 36 months were small and close to zero. Associations for the driest quintile increased with travel time: indistinguishable from zero at 10 minutes, they reached 5.22 (0.54 to 9.91) percentage points for infant wasting and 4.17 (0.14 to 8.19) for later stunting at 75 minutes, and 6.91 (0.87 to 12.94) and 6.24 (1.08 to 11.40) at 140 minutes. At the longest travel time, these differences corresponded to approximately 69% and 15% of the respective reference means. Estimates were robust to adjustment for postnatal exposure and local socioeconomic and environmental conditions.

**Interpretation:** Children living farther from health facilities appeared more vulnerable to prenatal hydroclimatic shocks. Our findings suggest that geographically accessible maternal and child health services may help buffer the adverse nutritional consequences of hydroclimatic shocks. Investments in accessible primary health care could therefore contribute to both maternal and child health and climate resilience. These findings highlight the importance of physical access to health care for climate adaptation in vulnerable rural settings.

## 1. Introduction

Climate change is reshaping hydroclimatic conditions worldwide, altering precipitation regimes, increasing variability in water balance, and intensifying extreme events such as droughts and flooding.^1,2^ Hydroclimatic shocks reduce agricultural productivity and household incomes and can adversely affect child health by disrupting food availability, diet quality, water security, and disease environments.^2,3^ Sub-Saharan Africa is among the regions most vulnerable to these shocks because of high exposure, strong dependence on rain-fed agriculture, and limited adaptive capacity.^2^ Climate projections suggest that droughts, heatwaves, and episodes of intense rainfall will become more frequent and more severe in many parts of the region.^2^ Young children are likely to bear a disproportionate share of the resulting health burden.^3^ Yet child health remains insufficiently reflected in national climate adaptation planning: only 43% of national adaptation plans mention child health, and 28% include no policy measure suitable for child health adaptation.^4,5^

Within early life, the prenatal period is of particular importance. The fetal origins literature has shown that adverse conditions in utero can have lasting effects on growth, health, cognition, and later-life human capital.^6^ During gestation, climatic shocks can affect fetal development through maternal undernutrition, infection risk, and physiological stress, because this period is characterised by rapid organ development and high nutritional demand.^7–9^ These pathways can contribute to child undernutrition and impaired growth in early life, which are commonly captured by wasting and stunting.^10–12^ However, multi-country evidence on prenatal hydroclimatic influences on child anthropometric outcomes in sub-Saharan Africa remains limited.^13^

Pregnancy is a period in which contact with the health system may occur through antenatal care, although the timing and frequency of antenatal contacts vary substantially across settings and extreme weather events can further disrupt access to maternal health services.^14,15^ Globally, most women receive at least one antenatal care contact.¹^5^ Health systems could therefore moderate the downstream consequences of hydroclimatic shocks through antenatal care, infection prevention and treatment, and early detection and management of child growth faltering.¹^6^ In the classic health care access framework, this buffering role depends on several dimensions of access, including physical accessibility, availability of good quality services, affordability, accommodation, and acceptability.^16^ Among these dimensions, physical accessibility is especially relevant in sub-Saharan Africa, where long travel times to health facilities remain a major barrier to service use, particularly in rural areas.^17,18^

In this study, we address two related questions: whether prenatal hydroclimatic conditions are associated with child undernutrition in sub-Saharan Africa, and whether these associations vary with physical access to health care. To do so, we combine georeferenced Demographic and Health Survey (DHS) data from 28 sub-Saharan African countries with high-resolution Standardized Precipitation–Evapotranspiration Index data and gridded estimates of travel time to the nearest health facility.^17,19^

Our study contributes to two strands of the literature. First, it extends evidence on the associations between hydroclimatic shocks and child health in sub-Saharan Africa by focusing on prenatal exposure and using data from 28 countries. By exploiting within-cluster variation in prenatal hydroclimatic conditions across birth cohorts while controlling for fixed local characteristics and common national shocks, the analysis identifies conditional associations between prenatal hydroclimatic stress and child undernutrition. We examine both drier and wetter hydroclimatic conditions and distinguish between wasting and stunting, thereby capturing short term and longer term anthropometric outcomes. Existing studies are often geographically narrow, focus on a single type of climatic exposure, or fail to clearly distinguish prenatal exposure from later early-life conditions.^7,8,10,20^ Second, and most importantly, our study advances the literature on climate adaptation and child health by examining whether physical access to health care is associated with variation in the relationship between prenatal hydroclimatic shocks and child undernutrition. Recent evidence suggests that household infrastructure may buffer the adverse effects of heatwaves on child feeding practices.²¹ Although adaptation and resilience in health systems are increasingly recognised as important responses to climate-related health risks,²²˒²³ direct evidence on whether poorer physical access to health care is associated with stronger nutritional consequences of prenatal hydroclimatic shocks remains scarce. Linking prenatal hydroclimatic exposure and objectively modelled travel time to the nearest health facility¹⁷ to child anthropometry across multiple countries, we provide, to our knowledge, the first large-scale assessment of whether physical access to care modifies the nutritional consequences of prenatal hydroclimatic shocks.

### Box: Research in context

#### Evidence before this study

We searched PubMed and Web of Science from database inception to March 29, 2026, using combinations of terms related to prenatal or early-life exposure (“prenatal”, “antenatal”, “in utero”, “maternal exposure”, “trimester”, “child”), hydroclimatic conditions (“heat”, “drought”, “flood*”, “rainfall”, “precipitation”, “hydroclim*”, “extreme weather”), child undernutrition outcomes (“undernutrition”, “stunting”, “wasting”, “underweight”, “z-score”, “anthropometry*”) without language restrictions. We did not include health care access directly in the search so as not to exclude studies with relevant health care access variables only mentioned in the full text rather than title, index or abstract. The search returned 821 records. We then screened the resulting records manually for studies investigating associations between prenatal hydroclimatic exposure and child anthropometric outcomes in sub-Saharan Africa, as well as whether these associations varied with physical access to health care. Thirteen studies fulfilled the eligibility criteria. Of these, eleven examined the associations between hydroclimatic exposure and child anthropometric outcomes, while two additionally incorporated measures of physical access to health care (see Appendix A1 for the search strategy).

A substantial body of evidence indicates that hydroclimatic conditions influence child anthropometric outcomes, with studies linking drought and heat to worse height- and weight-related outcomes, while findings for high humidity and excessive rainfall remain inconclusive, ranging from detrimental to null to beneficial effects. However, this literature is dominated by geographically narrow studies, typically focused on single countries and specific exposures such as drought or rainfall variability. Many studies were cross-sectional and relied on comparisons across locations, which are susceptible to confounding by local characteristics. Only a limited number of multi-country analyses have examined these associations in sub-Saharan Africa.

While this evidence points to adverse consequences of hydroclimatic exposure for child health, much less is known about whether these associations vary with health care access. Only two of the included studies incorporated physical access to health care; both were restricted to one or two countries and did not use objectively modelled travel time. We found no multi-country study in sub-Saharan Africa examining whether physical access to health care, captured by objectively modelled travel time to the nearest health facility, modifies the association between prenatal hydroclimatic exposure and child undernutrition.

#### Added value of this study

This study adds to the literature in two ways. First, it examines prenatal hydroclimatic exposure as a distinct exposure window in a large multi-country sample from sub-Saharan Africa, distinguishing between wasting and stunting and considering both drier and wetter conditions. Second, and most importantly, it assesses whether physical access to health care modifies these associations using an objective, geospatial measure of travel time to the nearest health facility rather than self-reported access measures. We show that associations of prenatal hydroclimatic exposure with child undernutrition differ by age and outcome, with wasting associations concentrated in infancy and stunting associations emerging later in early childhood. We further show that these adverse associations are stronger where travel times to the nearest health facility are longer. To our knowledge, this is the first multi-country study in sub-Saharan Africa to examine whether objectively modelled physical access to health care modifies the association between prenatal hydroclimatic shocks and child anthropometric outcomes.

#### Implications of all the available evidence

Taken together, current evidence and our findings suggest that prenatal hydroclimatic conditions are relevant for child undernutrition and that these associations vary with physical access to health care. The findings highlight the importance of geographical access to health services for maternal and child health and suggest that improving accessibility can also form part of climate adaptation strategies, particularly in remote and climate vulnerable settings. National adaptation plans, which rarely address child health, could consider geographical access to maternal and child health services as an adaptation target.

## 2. Methods

We conducted a retrospective geospatial analysis combining georeferenced Demographic and Health Survey (DHS) data with gridded hydroclimatic data and estimates of physical access to health care in sub-Saharan Africa. Hydroclimatic exposure was measured using the Standardized Precipitation–Evapotranspiration Index (SPEI) from a global high-resolution drought dataset at 0·05° spatial resolution for 1981–2022.^19^ Physical access to health care was measured using a gridded dataset of estimated travel time to the nearest health facility at 1 × 1 km spatial resolution.^17^ DHS cluster coordinates were linked to the SPEI and travel-time grids using cluster latitude and longitude.^24^

The analytic sample was restricted to rural households that had not moved between gestation and interview, to reduce misclassification of in-utero exposure arising from residential mobility. The final sample used in the main adjusted models comprised 189 949 children aged 0–59 months with complete covariate information from 28 countries surveyed between 1988 and 2019 (appendix table S1). In a sub analysis of DHS surveys for which geospatial data on physical access to health care were available, we examined effect modification in a pooled cross sectional sample of 38 985 children from 10 countries (appendix table S2). DHS surveys were approved by the ICF Institutional Review Board and by national ethics committees in each country, and respondents gave informed consent. This secondary analysis used anonymised, publicly available data and did not require additional ethical approval.

The primary outcomes were wasting and stunting among children aged 0–59 months. These outcomes were based on weight-for-height z scores and height-for-age z scores, respectively, calculated using WHO Child Growth Standards. Children with a weight-for-height z score below –2 were classified as wasted, and those with a height-for-age z score below –2 were classified as stunted. Wasting was used to capture acute undernutrition, whereas stunting was used to capture chronic growth faltering arising over gestation and early childhood.^11,12^

For the main analyses, prenatal exposure was defined as the SPEI at the 9 month timescale in each child’s month of birth. Because this index summarises the climatic water balance over the preceding 9 months, it corresponds to the gestational exposure window. Preconception exposure was not examined. SPEI is standardised relative to local historical conditions: negative values indicate drier and positive values wetter conditions than the local norm, and values close to zero indicate conditions close to that norm.^19,25^ It therefore captures location specific anomalies rather than absolute levels of rainfall, which allows anomalies to be compared across places and over time. To allow for nonlinear associations, we classified prenatal SPEI into quintiles of its distribution in the full matched DHS sample. Quintile 3 (−0·26 to 0·26) contains the values closest to the local norm and served as the reference category. Quintiles 1 (−4·74 to −0·93) and 2 (−0·93 to −0·26) represent the driest and second driest parts of the distribution, and quintiles 4 (0·26 to 0·98) and 5 (0·98 to 3·21) the second wettest and wettest. These categories represent relative positions within the observed distribution rather than formal drought or flood categories.

Health care access was measured as estimated travel time to the nearest health facility and linked to the same DHS cluster coordinates used for assigning prenatal SPEI exposure. The travel-time dataset was available at 1 × 1 km spatial resolution and was constructed using geolocated health care facilities from OpenStreetMap and the Kenya Medical Research Institute–Wellcome Trust Programme, combined with a cost–distance algorithm incorporating road networks, land cover, and topography.^17^ This provided an objective measure of physical access to care, rather than self-reported distance or travel time. Self-reported measures can reflect respondents’ prior care seeking, health needs and knowledge of local services, and may therefore be correlated with child health outcomes independently of actual access. The modelled measure is assigned at the cluster level and does not depend on individual reporting. The measure captures physical accessibility to care rather than realised use of care. In the main interaction models, travel time was entered in logarithmic form to allow for a non-linear gradient in access, and predicted differences were also evaluated at selected travel times to aid interpretation.

### Statistical analysis

We estimated linear probability models for wasting and stunting. Because both outcomes are binary, coefficients are interpreted as absolute differences in outcome probability and are expressed in percentage points when reported in the text and figures, together with 95% confidence intervals. The baseline specification was:

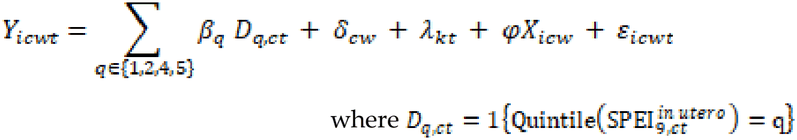

*Y_icwt_* denotes the outcome for child *i* in DHS cluster *c,* interviewed in survey wave *w*, and born in month-year *t*. In the main analyses, *Y_icwt_* was a binary indicator equal to 1 if the child was wasted or stunted, and 0 otherwise. *D_q,ct_* is the Standardized Precipitation-Evapotranspiration Index at the 9 month timescale in the child’s month of birth. Indicators for quintiles 1, 2, 4, and 5 were included, with quintile 3 as the reference. The coefficients β_q_ therefore capture the adjusted difference in the probability of child undernutrition between children exposed in utero to dry or wet conditions and those exposed to normal prenatal climatic conditions. δ*_cw_* denotes DHS cluster-by-wave fixed effects, which absorb time-invariant local characteristics within clusters and survey waves. *λ_kt_* denotes country-by-birth-month-year fixed effects, which control for common national shocks and seasonality in month and year of birth. *X_icw_* is a vector of child, maternal, and household covariates, listed in appendix table S1. Standard errors are clustered at the DHS cluster level. Because short-run hydroclimatic anomalies are plausibly exogenous to household-level characteristics, this design reduces concerns about confounding in the main coefficients, although bias from unobserved time-varying local shocks correlated with both prenatal hydroclimatic exposure and child undernutrition cannot be ruled out. We estimated these models separately for three age groups (0–12, 13–36, and 37– 59 months of age at interview). To account for multiple testing, we controlled the false discovery rate using the Benjamini Hochberg procedure. We additionally tested the four nonreference SPEI categories jointly within each focal age specific outcome model.

To assess whether physical access to health care modified the associations of the baseline specification, we estimated a second specification interacting prenatal SPEI categories with logged travel time to the nearest health facility:

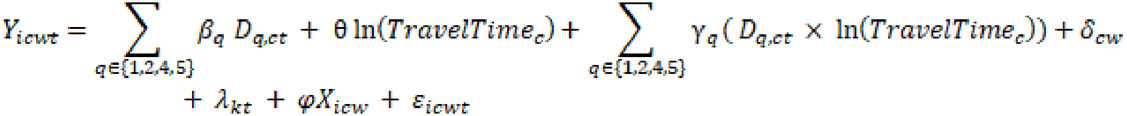

*ln(TravelTime_c_)* denotes the logarithm of estimated travel time to the nearest health facility for DHS cluster *c*. In this specification, the adjusted difference in the probability of child undernutrition associated with prenatal exposure in quintile *q*, relative to quintile 3, depends on travel time and is given by *β_q_ + γ_q_ ln(TravelTime_c_).* We therefore report predicted probability differences at selected travel times to aid interpretation. The interaction coefficients *γ_q_* indicate whether the estimated associations of prenatal hydroclimatic exposure vary with physical access to care. Travel time is constant within clusters, and its main effect is therefore not included in the regression as it is absorbed by cluster fixed effects.

Robustness checks used severe wasting and severe stunting (z scores below −3; appendix tables S9 and S10), models without covariates (appendix tables S11 and S12), additional adjustment for postnatal SPEI, measured between birth and interview for children aged 0 to 12 months and over the first year of life for older children (appendix table S13), and baseline models estimated in the access subsample (appendix tables S6 and S7). To assess whether heterogeneity by travel time reflected broader local infrastructure, economic or environmental conditions, we further allowed associations to vary with sanitation access, cropland share and nighttime light intensity as a proxy for local economic activity (appendix table S8). Data sources and construction are described in appendix section A2.

## 3. Results

Prenatal hydroclimatic exposure was associated with wasting and stunting, although the magnitude and timing of the estimated coefficients differed across outcomes and age groups (figures 1 and 2).

**Figure 1:**
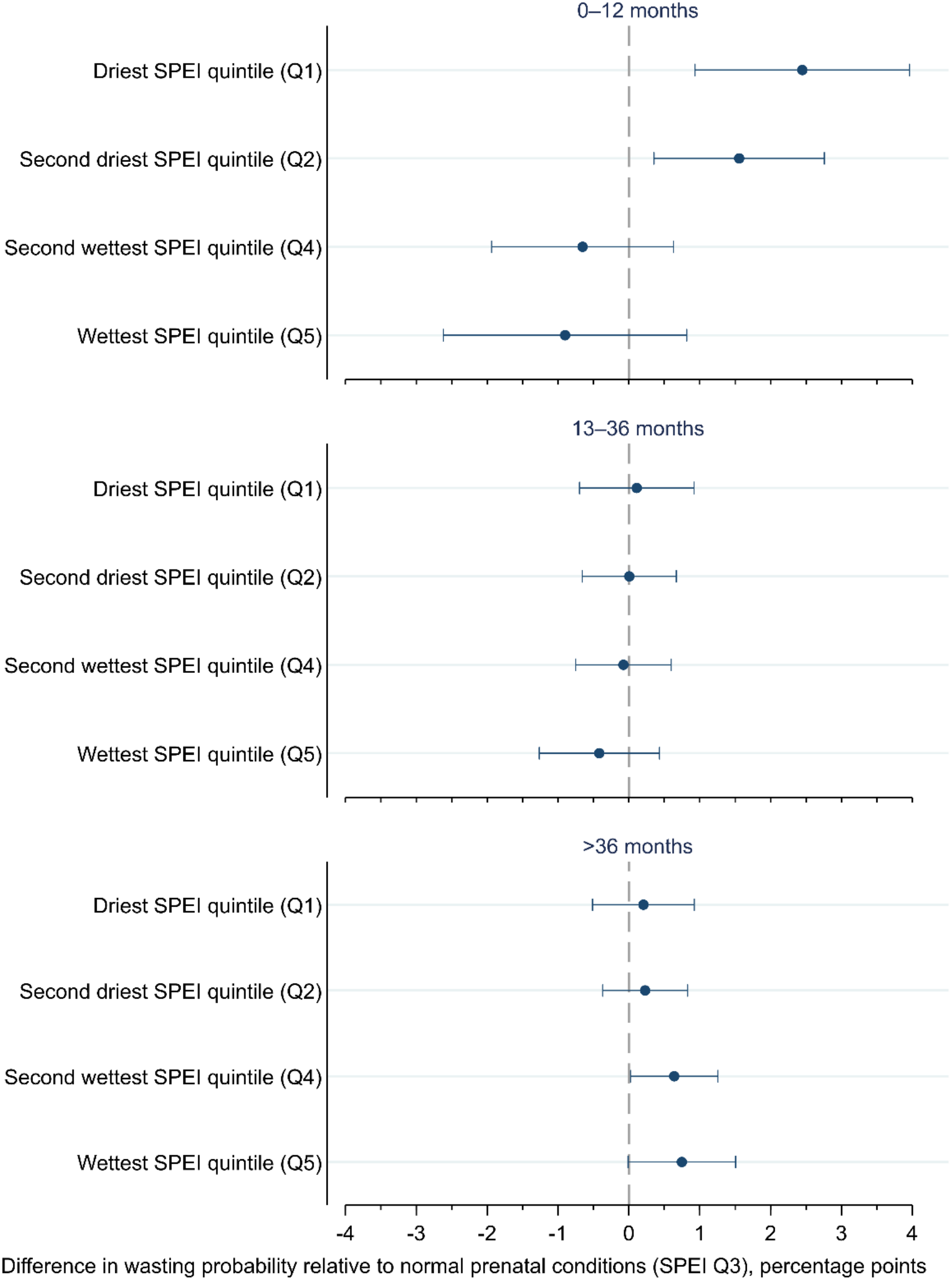
Estimated associations of prenatal hydroclimatic conditions with child wasting by age group. Notes: Coefficients from linear probability models estimating associations between prenatal hydroclimatic conditions and the probability of wasting. Prenatal hydroclimatic exposure is measured using quintiles of the in utero SPEI distribution, with quintile 3 as the reference category. Quintile 1 represents the driest conditions, quintile 2 the second driest conditions, quintile 4 the second wettest conditions, and quintile 5 the wettest conditions within the observed prenatal SPEI distribution. Associations are shown separately for children aged 0 to 12 months, 13 to 36 months, and older than 36 months. Models adjust for maternal age, sex of household head, child sex, household size, number of children ever born, maternal education, and household wealth quintile, and include DHS cluster by wave fixed effects and country by birth month year fixed effects. Error bars indicate 95% CIs, with standard errors clustered at the DHS cluster level. Full regression results are reported in appendix table S3.

**Figure 2:**
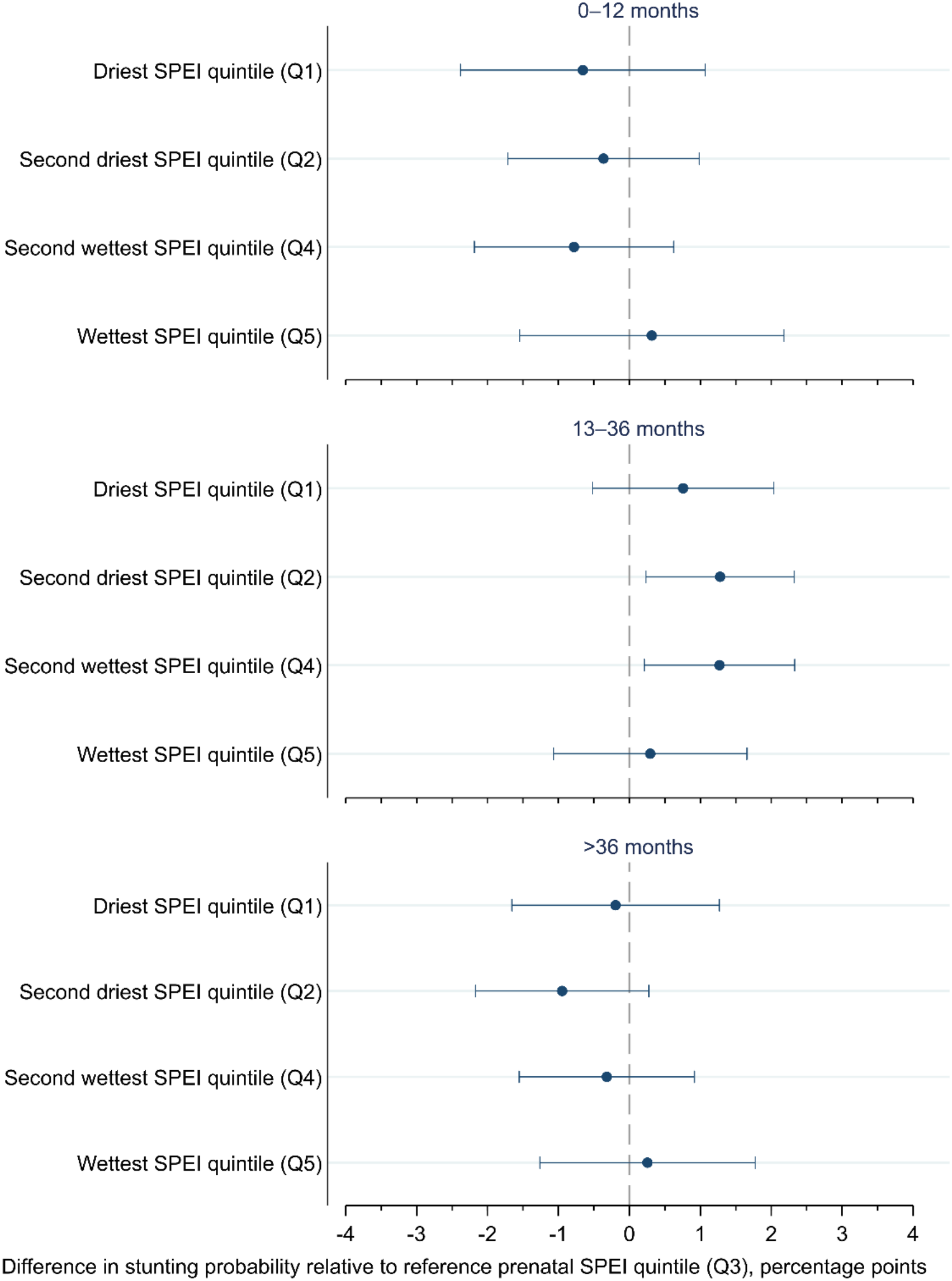
Estimated associations of prenatal hydroclimatic exposure with child stunting by age group. Notes: Coefficients are from linear probability models estimating the association between hydroclimatic conditions during gestation and the probability of stunting. Prenatal hydroclimatic exposure is measured using quintiles of the in utero SPEI distribution, with SPEI quintile 3 as the reference category. Quintile 1 represents the driest, quintile 2 the second driest, quintile 4 the second wettest, and quintile 5 the wettest conditions in the observed SPEI distribution. Estimates are shown separately for children aged 0 to 12 months, 13 to 36 months, and older than 36 months. Models adjust for maternal age, sex of the household head, child sex, household size, number of children ever born, maternal education, and household wealth quintile, and include DHS cluster by wave fixed effects and country by birth month year fixed effects. Error bars indicate 95% confidence intervals, with standard errors clustered at the DHS cluster level. Full regression results are reported in Appendix Table S4.

For wasting in the full sample, estimated associations were close to zero (appendix figure S1). As shown in figure 1, among children aged 0 to 12 months, exposure to the driest prenatal SPEI quintile was associated with a 2·43 percentage point higher probability of wasting (95% CI 0·62 to 4·24), corresponding to an increase of about 16% relative to the reference mean. Exposure to the second driest prenatal SPEI quintile was associated with a 1·49 percentage point higher probability (0·05 to 2·92), equivalent to an increase of about 10%. The four nonreference SPEI categories were jointly associated with wasting in this age group (p=0·032). After controlling the false discovery rate using the Benjamini Hochberg procedure, the q values were 0·058 for the driest quintile and 0·100 for the second driest quintile. Corresponding associations among children aged 13 to 36 months and older than 36 months were close to zero. Associations for the second wettest and wettest prenatal SPEI quintiles were small and not consistently different from zero across age groups.

For stunting, estimated associations in the full sample and among children aged 0 to 12 months were small and not statistically significant (appendix figure S1). By contrast, as shown in figure 2, among children aged 13 to 36 months, exposure to the second driest prenatal SPEI quintile was associated with a 1·31 percentage point higher probability of stunting (95% CI 0·07 to 2·55), equivalent to a 2·6% increase relative to the reference mean, whereas the estimated association for the driest quintile was 0·76 percentage points (–0·76 to 2·27). In the same age group, exposure to the second wettest prenatal SPEI quintile was also associated with a 1·28 percentage point higher probability of stunting (95% CI 0·03 to 2·54), likewise 2·6%, whereas the estimated association for the wettest quintile was close to zero. The four nonreference SPEI categories were jointly associated with stunting in this age group (p=0·053). After controlling the false discovery rate using the Benjamini Hochberg procedure, the q values were 0·089 for both the second driest and second wettest quintiles. Associations among children older than 36 months were again small and close to zero.

Results were broadly similar when severe wasting and severe stunting were used as outcomes (appendix tables S9 and S10), when covariates were omitted (appendix tables S11 and S12), and when the baseline models were additionally adjusted for hydroclimatic conditions after birth (appendix table S13).

Because associations in the main analyses were concentrated in wasting among children aged 0–12 months and stunting among children aged 13–36 months, the health care access analysis focused on these two age groups. Figure 3 presents percentage point differences in wasting and stunting probability for the driest and wettest prenatal SPEI quintiles relative to the middle reference quintile, evaluated at selected travel times to the nearest health facility, with 95% CIs. Full coefficient estimates for all prenatal SPEI categories and their interactions with travel time are reported in appendix table S5.

**Figure 3:**
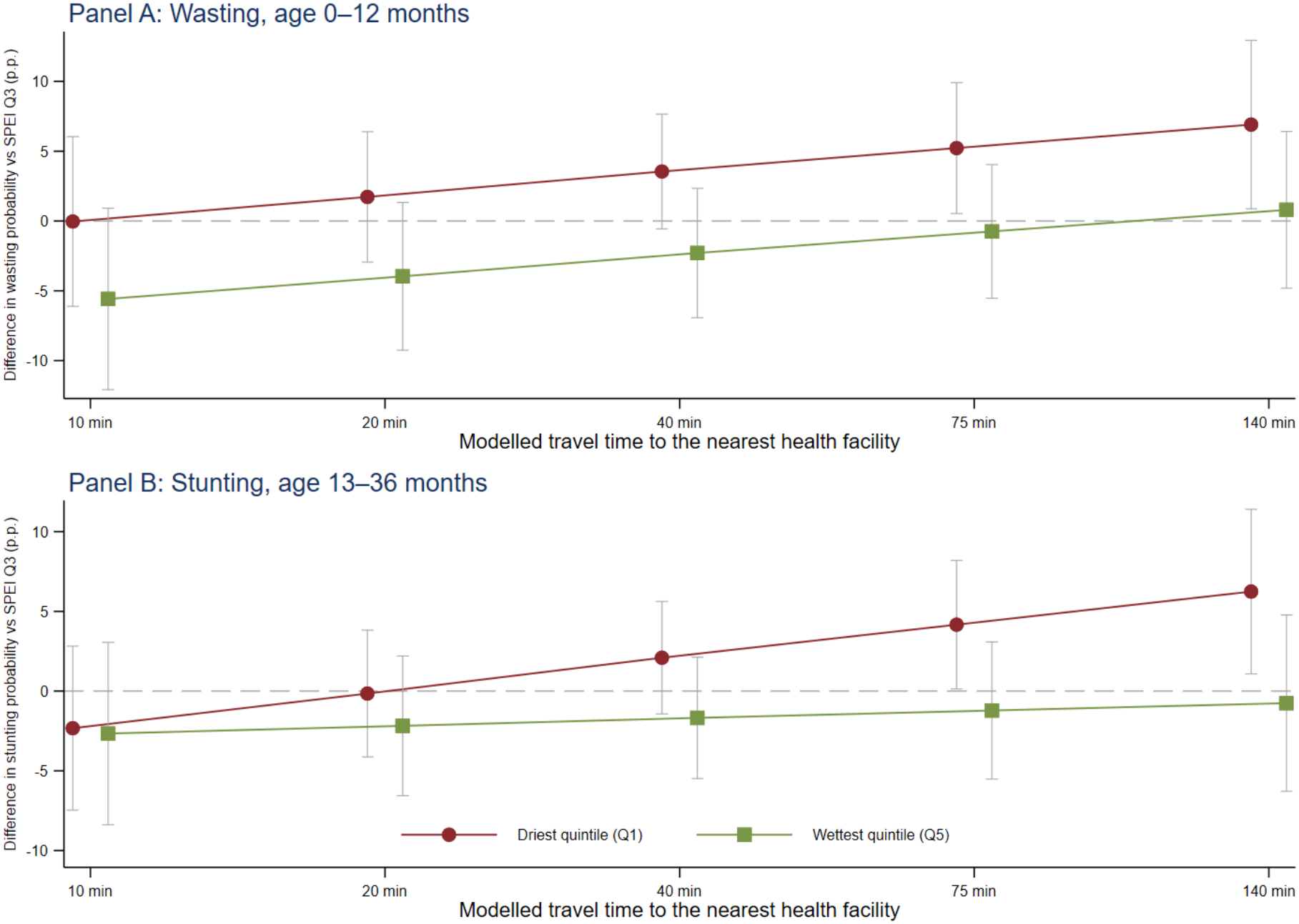
Estimated associations of the driest and wettest prenatal SPEI quintiles with child wasting and stunting by travel time to the nearest health facility. Notes: Predicted differences are from linear probability models estimating the association between prenatal hydroclimatic conditions and the probability of child undernutrition at selected travel times to the nearest health facility. Prenatal hydroclimatic exposure is measured using quintiles of the in utero SPEI distribution, with SPEI quintile 3 as the reference category. Quintile 1 represents the driest and quintile 5 the wettest conditions in the observed SPEI distribution. Estimates are shown for wasting among children aged 0–12 months and for stunting among children aged 13–36 months. Estimates are evaluated at travel times of 10, 20, 40, 75, and 140 minutes, based on models interacting prenatal SPEI quintiles with logged travel time to the nearest health facility. Models adjust for maternal age, sex of household head, child sex, household size, number of children ever born, maternal education, and household wealth quintile, and include DHS cluster by wave fixed effects and country by birth month year fixed effects. Error bars indicate 95% CIs, with standard errors clustered at the DHS cluster level. Full regression results are reported in appendix table S5.

In panel A of figure 3, for children aged 0–12 months, the estimated difference in wasting probability for the driest prenatal SPEI quintile increased with travel time, from −0·03 percentage points at 10 minutes (95% CI −6·11 to 6·04) to 3·55 percentage points at 40 minutes (−0·56 to 7·65), 5·22 percentage points at 75 minutes (0·54 to 9·91), and 6·91 percentage points at 140 minutes (0·87 to 12·94). At 140 minutes, this difference corresponded to about 69% of the reference mean. For the wettest prenatal SPEI quintile, 95% CIs included zero at all travel times. The interaction terms with travel time were jointly significant (p=0·0003; appendix table S5).

In panel B of figure 3, for children aged 13–36 months, the estimated difference in stunting probability for the driest quintile also increased with travel time, from −2·33 percentage points at 10 minutes (95% CI −7·47 to 2·82) to 4·17 percentage points at 75 minutes (0·14 to 8·19) and 6·24 percentage points at 140 minutes (1·08 to 11·40), corresponding to about 15% of the reference mean at the longest travel time. For the wettest quintile, 95% CIs included zero at all travel times. The interaction terms with travel time were jointly significant at the 10% level for stunting (p=0·086). For neither outcome did the travel time gradient differ significantly between the driest and wettest quintiles (wasting p=0·91, stunting p=0·17).

Results were broadly similar when the baseline hydroclimatic models were re estimated in the restricted health care access subsample (appendix tables S6 and S7). The travel time gradient was also substantively similar when associations were allowed to vary with sanitation access, cropland share and nighttime light intensity as a proxy for local economic activity (appendix table S8).

## 4. Discussion

Prenatal hydroclimatic conditions were associated with child undernutrition in sub-Saharan Africa, but the timing and magnitude of these associations differed by outcome and age. Wasting associations were concentrated in infancy and stunting associations at ages 13 to 36 months, suggesting that prenatal stress may manifest first as acute nutritional deficits and later as cumulative growth faltering. Associations were similar after adjustment for postnatal hydroclimatic conditions, making persistent stress after birth an unlikely explanation. The weak coefficients in the pooled sample indicate that aggregate estimates can obscure windows of vulnerability specific to age. Adverse associations were also stronger where physical access to health care was poorer. At the longest travel times, the estimated associations represented a sizable share of the mean under normal prenatal climatic conditions, about 69% for wasting and 15% for stunting at 140 minutes.

These patterns are consistent with a prenatal vulnerability framework. The fetal origins literature suggests that adverse conditions during gestation can have persistent effects on postnatal growth and health, particularly when maternal nutrition, infection risk, or physiological stress are affected during critical developmental windows.^6–8,10^ The earlier emergence of wasting and the later appearance of stunting are biologically plausible, because wasting reflects more acute nutritional stress, whereas stunting captures cumulative growth faltering over gestation and the first 2 years of life.^11,12^ The positive coefficients for both the second driest and second wettest prenatal SPEI quintiles in the stunting models suggest that associations were not confined to one end of the observed hydroclimatic distribution and might operate through different nutritional or disease related pathways.^26^

The findings also suggest that health systems can form part of climate adaptation. Although health care is unlikely to offset broader climate related declines in food availability, dietary diversity, or micronutrient intake, existing maternal and child health services may mitigate some of the downstream consequences of hydroclimatic exposure through antenatal care, counselling, growth monitoring, infection prevention, and timely management of child illness.^14,27^ In sub-Saharan Africa, approaches such as Integrated Management of Childhood Illness (IMCI) and community based management of acute malnutrition (CMAM) provide established mechanisms for identifying and managing acute childhood illness and malnutrition.^28,29^ These approaches provide plausible mechanisms through which geographical access to health services could be particularly relevant for undernutrition and might help explain why, relative to baseline prevalence, the travel time gradient was larger for wasting than for stunting. Our findings are therefore consistent with the possibility that geographically accessible health services can buffer some acute nutritional consequences of hydroclimatic shocks, with potentially smaller relative benefits for the cumulative processes underlying stunting.

We also assessed whether heterogeneity by travel time might reflect broader geographic disadvantage rather than physical access to care per se. The travel-time gradient remained substantively similar when associations were allowed to vary with local crop share, sanitation access and nighttime light intensity, suggesting that the observed heterogeneity is not solely driven by these related dimensions of vulnerability. Taken together, these findings are consistent with a potential buffering role of physical access to health care.

The prenatal period is not only biologically sensitive but also programmatically important, because it represents one of the few stages of the life course in which contact with health services is relatively common.^14^ In settings where droughts and other hydroclimatic shocks during pregnancy are becoming more frequent, improving physical access to antenatal and child health services could help reduce nutritional risks in early life. In practical terms, these findings point to the value of strengthening geographically accessible maternal and child health services in climate-vulnerable rural areas, including through outreach platforms, transport support, community-based services, and stronger primary care systems that can improve the timeliness of prevention, detection, and treatment.^18,27^

This study has several strengths. It combines comparable household survey data from a large set of sub-Saharan African countries with high-resolution hydroclimatic data and an objective geospatial measure of travel time to the nearest health facility.^17,19,24^ By exploiting within-cluster variation in prenatal hydroclimatic conditions across birth cohorts, while controlling for fixed local characteristics and common national shocks, the analysis identifies conditional associations between prenatal hydroclimatic conditions and child undernutrition. It also distinguishes between wasting and stunting and between dry and wet conditions, allowing a more differentiated assessment of acute and longer-term child undernutrition.^11,12^

Several limitations should be considered. First, travel time captures physical access to health care rather than actual use or quality of care, and is available only for a more recent subsample. At the same time, it provides a direct measure of the geographic constraints on reaching care, which is the dimension of health care access relevant to our analysis. Future research combining accessibility with health care utilisation and service quality could provide a more comprehensive assessment of how health systems shape vulnerability to hydroclimatic conditions. Second, residual confounding by local socioeconomic or infrastructural conditions cannot be fully excluded. This concern is partly mitigated by DHS cluster survey wave fixed effects, which account for all time invariant local characteristics, our controls for household wealth, and the similar results obtained when allowing associations to vary with sanitation access, local cropland share and nighttime light intensity as a proxy for local economic activity. Finally, anthropometric outcomes are observed only among children who survived until the survey. However, selective mortality is unlikely to explain the observed associations, since adverse hydroclimatic conditions that disproportionately reduce survival among more vulnerable children^30^ would more likely attenuate than exaggerate the estimated associations.

Despite these limitations, our results suggest that prenatal hydroclimatic conditions are associated with child undernutrition in climate-vulnerable settings. Our findings further highlight the importance of physical access to health services for maternal and child health and suggest that it may also form part of climate adaptation, especially in rural sub-Saharan Africa, where long travel times remain a major barrier to timely care. Investments in geographically accessible primary care, outreach platforms and links to community health workers could therefore yield maternal and child health benefits while strengthening resilience to climate-related shocks. Protecting early-life nutrition is likely to require treating maternal and child health systems not only as service-delivery platforms, but also as part of the infrastructure needed for climate adaptation.

## Contributors

CS conceptualised the study. CS designed the methods and wrote the original draft of the manuscript. CS, JM, and PvH did the statistical analysis. JM curated the data. PvH did the literature review and contributed to writing the original draft. TB supervised the study process. BS, WWF, AM, and SN critically revised the manuscript for important intellectual content. All authors contributed to the interpretation of the results, editing, and revising of the final manuscript. CS and JM directly accessed and verified the underlying data reported in the manuscript. All authors had full access to all the data in the study and had final responsibility for the decision to submit for publication.

## Data sharing

All data used in this study are from publicly available sources. Harmonised Demographic and Health Survey data are available from IPUMS DHS upon registration and subject to the terms of use of the DHS Program. SPEI data, gridded travel time estimates, cropland, sanitation, and nighttime light data are publicly available from the sources cited in the Methods and appendix.

## Data Availability

All data used in this study are available from publicly accessible sources. Harmonised Demographic and Health Survey data are available from IPUMS DHS (https://www.idhsdata.org/) upon registration and subject to the terms of use of the DHS Program. SPEI data, gridded travel time estimates, cropland, sanitation, and nighttime light data are publicly available from the sources cited in the Methods and appendix.

https://doi.org/10.5285/ac43da11867243a1bb414e1637802dec

https://doi.org/10.11588/data/RGM2AW

https://glad.geog.umd.edu/dataset/croplands

https://ghdx.healthdata.org/record/ihme-data/lmic-wash-access-geospatial-estimates-2000-2017

https://doi.org/10.7910/DVN/15IKI5

## Acknowledgments

We acknowledge support from the German Federal Ministry for Economic Cooperation and Development (BMZ) through the IDOS research projects “Fostering resilience through Health and Social Protection policies in times of multiple crises” and “Promoting Global Health and Social Protection for a Life in Dignity”. JM acknowledges funding by the German Research Foundation (DFG) under Germany’s Excellence Strategy (EXC 2126/2, 390838866) and through CRC TR 224 (Project B07). We thank Himal Acharya, Vincent Tanutama and Aijie Zhang for excellent research assistance, and IPUMS DHS and the DHS Program for providing access to the harmonised survey data.

## Declaration of generative AI and AI-assisted technologies

During the preparation of this work, the authors used Claude (Anthropic) to assist with language editing, shortening and restructuring of text, and checking consistency between the manuscript, tables and submission forms. Claude was also used to prescreen records identified in the literature search for eligibility, as described in appendix section A1. After using this tool, the authors reviewed and edited the content as needed and take full responsibility for the content of the publication.

## Appendix

### A1 Search Strategy

We searched Pubmed and Web of science using the following search terms:

(Heat OR drought OR flood* OR rainfall OR precipitation OR hydroclim* OR “extreme weather”) AND (undernutrition OR stunting OR wasting OR underweight OR “z-score” OR anthropometry*) AND (prenatal OR antenatal OR “in utero” OR “maternal exposure” OR trimester OR child)

We pre-screened eligibility of all resulting records via Claude AI. Eligibility of all records was then verified manually by the researchers in a two-step screening process (1. Title/abstract, 2. Full-text). We restricted inclusion to studies situated in Sub-Saharan Africa, and published from 2000 onwards to reflect the availability of high-resolution climatic data and geospatial linkage methods. Eligibility was determined via the following exclusion and inclusion criteria:

*1. Publication date*

Include studies published in or after the year 2000 Exclude studies published before the year 2000

*2. Study design/type*

Include Empirical quantitative studies, including meta-analysis

Exclude editorials, commentaries, narrative reviews, protocols, only qualitative studies, systematic reviews, grey literature (e.g. reports)

*3. Population*

Exclude adult-only populations, studies without child outcomes, and non-human studies Include human studies involving:

- children aged 0–5 years or
- mother–child dyads / birth cohorts

*4. Outcomes*

Exclude studies without at least one child anthropometric outcome Include studies reporting at least one child anthropometric outcome:

- stunting (HAZ < −2)
- wasting (WHZ < −2)
- underweight (WAZ)
- height-for-age, weight-for-age, BMI-for-age
- other standardized child growth measures

*5. Hydroclimatic Exposure*

Exclude studies without hydroclimatic exposure

Include studies with exposure measuring hydroclimatic or climate-related variation, including:

- rainfall
- precipitation
- drought
- temperature extremes
- climate or weather shocks

*6. Prenatal exposure (exclusion only after full-text analysis)*

Include studies if exposure occurs during the prenatal period (in utero, gestation, or pregnancy), and can be distinguished from postnatal exposure.

*7. Geographical coverage*

Exclude studies that are not situated in Africa, Sub-Saharan Africa or a Sub-Saharan African country, or low-and-middle income countries (LMICs).

Include studies situated in Sub-Saharan Africa or countries within Sub-Saharan Africa, or studies spanning several low- and middle-income countries.

*8. Health care access as effect modifier (exclusion only after full-text analysis)*

Include studies in the health care access subset if they incorporate a measure of perceived or actual physical access to a health facility or health worker and statistically assess whether physical access modifies the association between prenatal hydroclimatic exposure and child anthropometric outcomes.

Exclude studies from this subset if they measure only quality of care, use indirect proxies of accessibility (e.g. distance to the nearest city), or do not statistically assess effect modification by physical access to health care.

Studies without a measure of health care access remain eligible for inclusion in the broader review of prenatal hydroclimatic exposure and child anthropometric outcomes.

The following prompts were used in Claude for pre-screening: “Screen these titles and abstracts using my inclusion/exclusion criteria.” “Classify each paper as: 1. Include 2. Exclude 3. Maybe”.

**Figure A1:**
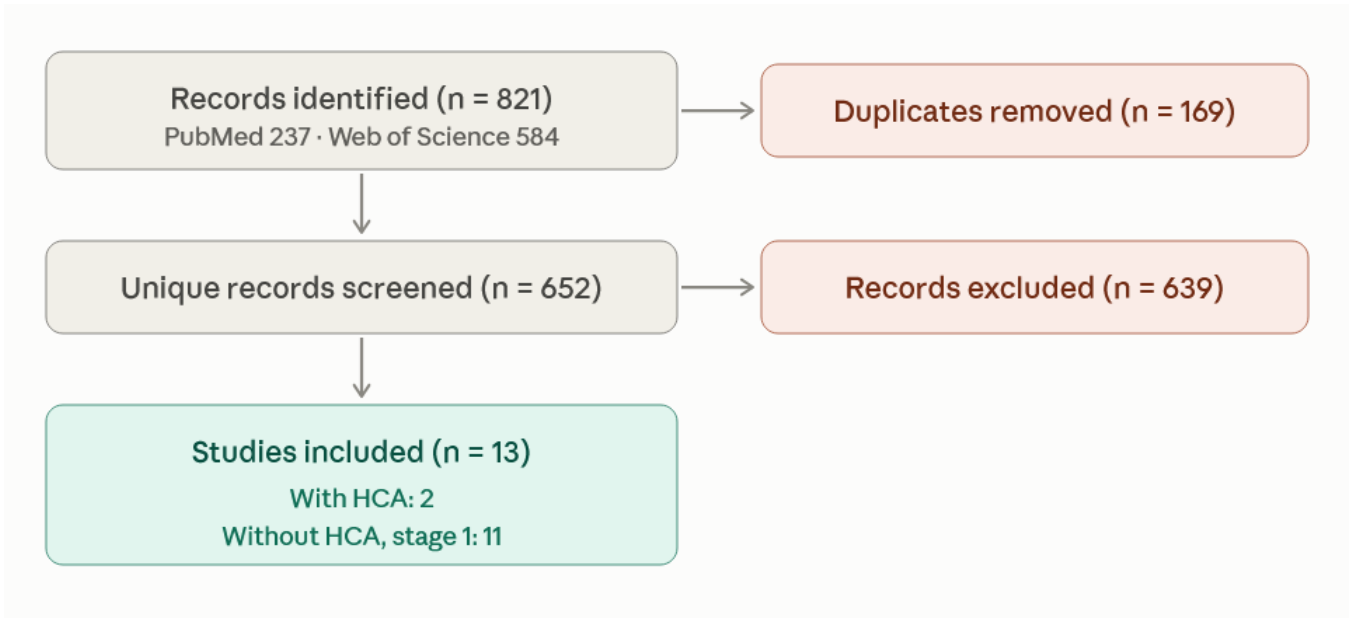
Prisma screening diagram.

### A2 Additional geospatial variables

#### Cropland share

We measured the local agricultural environment using the satellite based cropland maps of Potapov and colleagues, which classify land at 30 m resolution as cropland or non cropland for the years 2003, 2007, 2011, 2015 and 2019.¹ For each DHS cluster, we calculated the share of land classified as cropland within a 10 km radius and matched each child to the temporally closest available map. Satellite based cropland maps may underestimate smallholder cultivation.

#### Improved sanitation access

We used the annual gridded estimates of Deshpande and colleagues, available for 2000 to 2017 at approximately 5 km resolution, of the share of the population with access to any improved sanitation facility, including sewer or septic systems, latrines and composting toilets.² Values were averaged within a 10 km radius of each DHS cluster and assigned for the child’s year of birth. For children born after 2017, we assigned the 2017 value.

#### Night time lights

We used satellite derived night time lights as a proxy for local economic activity, a measure widely used where subnational economic statistics are limited.³ We used the LRCC-DVNL dataset,⁴ which harmonises DMSP/OLS observations and VIIRS observations converted to the DMSP scale (DVNL) into a consistent annual series from 1992 to 2022 on a scale from 0 to 63, using machine learning based calibration to ensure continuity across sensors. Annual values were averaged within a 10 km radius of each DHS cluster.

Values were taken from the calendar year preceding the child’s year of birth, so that the measure precedes prenatal exposure. Because most rural clusters showed no detectable light, we used a binary indicator for any detectable light (13·5% of children in the travel time sample).

Cropland share entered the regression models as a proportion (0 to 1), sanitation access in percent, and night time lights as a binary indicator. Summary statistics for the health care access subsample are reported in appendix table S2.

---

**Figure S1:**
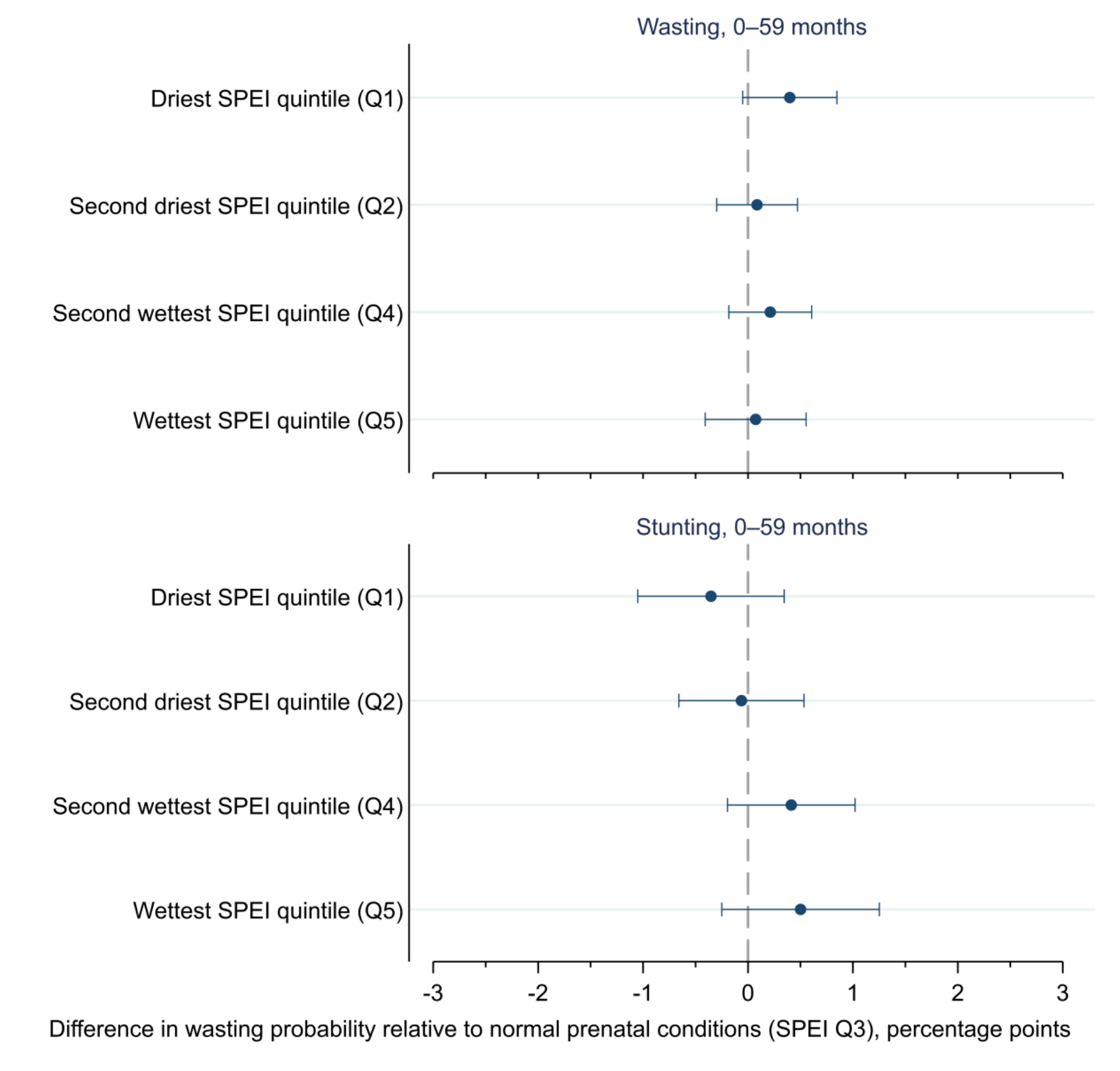
Estimated associations of prenatal hydroclimatic conditions with child wasting and stunting among children aged 0–59 months. Notes: Coefficients from linear probability models estimating associations between prenatal hydroclimatic conditions and the probability of wasting and stunting. Prenatal hydroclimatic exposure is measured using quintiles of the in utero SPEI distribution, with quintile 3 as the reference category. Quintile 1 represents the driest conditions, quintile 2 the second driest conditions, quintile 4 the second wettest conditions, and quintile 5 the wettest conditions within the observed prenatal SPEI distribution. Estimates are shown for children aged 0 to 59 months. Models adjust for maternal age, sex of household head, child sex, household size, number of children ever born, maternal education, and household wealth quintile, and include DHS cluster by wave fixed effects and country by birth month year fixed effects. Error bars indicate 95% CIs, with standard errors clustered at the DHS cluster level. Full regression results are reported in appendix tables S3 and S4.

**Table S1:** Summary statistics for main sample of children aged 0–59 months.

|  | Mean | SD | Min. | Max. | N |
|---|---|---|---|---|---|
| **Outcomes** |  |  |  |  |  |
| Wasted (%) | 10.53 | 30.70 | 0 | 100 | 189949 |
| Stunted (%) | 42.97 | 49.48 | 0 | 100 | 189949 |
| **Main Explanatory Variables** |  |  |  |  |  |
| *SPEI-In Utero Quintile* |  |  |  |  |  |
| Driest (−4.74 ≤ spei_utero ≤ −0.93) (%) | 20.15 | 40.11 | 0 | 100 | 189949 |
| Second driest (−0.93 < spei_utero ≤ −0.26) (%) | 21.42 | 41.03 | 0 | 100 | 189949 |
| Reference (−0.26 < spei_utero ≤ 0.26) (%) | 20.93 | 40.68 | 0 | 100 | 189949 |
| Second wettest (0.26 < spei_utero ≤ 0.98) (%) | 19.99 | 40.00 | 0 | 100 | 189949 |
| Wettest (0.98 < spei_utero ≤ 3.21) (%) | 17.51 | 38.00 | 0 | 100 | 189949 |
| **Control Variables** |  |  |  |  |  |
| *Mother's Age* |  |  |  |  |  |
| ≤14 (%) | 0.15 | 3.93 | 0 | 100 | 189949 |
| *15-17 (%)* | 4.53 | 20.80 | 0 | 100 | 189949 |
| 18-19 (%) | 8.24 | 27.49 | 0 | 100 | 189949 |
| 20-24 (%) | 26.47 | 44.12 | 0 | 100 | 189949 |
| 25-29 (%) | 24.60 | 43.07 | 0 | 100 | 189949 |
| 30-34 (%) | 18.11 | 38.51 | 0 | 100 | 189949 |
| 35-39 (%) | 11.94 | 32.42 | 0 | 100 | 189949 |
| *40+ (%)* | 5.96 | 23.67 | 0 | 100 | 189949 |
| *Mother's Education* |  |  |  |  |  |
| No Education (%) | 51.86 | 49.97 | 0 | 100 | 189949 |
| Primary (%) | 35.87 | 47.96 | 0 | 100 | 189949 |
| Secondary or Higher (%) | 12.27 | 32.81 | 0 | 100 | 189949 |
| Female child (%) | 50.02 | 49.50 | 0 | 100 | 189949 |
| Male Household Head (%) | 83.92 | 36.73 | 0 | 100 | 189949 |
| Household Size | 7.11 | 3.52 | 2 | 30 | 189949 |
| No. of Children Born in Household | 4.39 | 2.58 | 1 | 18 | 189949 |
| *Household Wealth Quintile* |  |  |  |  |  |
| First Wealth Quintile (%) | 30.32 | 45.97 | 0 | 100 | 189949 |
| Second Wealth Quintile (%) | 27.05 | 44.42 | 0 | 100 | 189949 |
| Third Wealth Quintile (%) | 22.94 | 42.05 | 0 | 100 | 189949 |
| Fourth Wealth Quintile (%) | 15.10 | 35.81 | 0 | 100 | 189949 |
| Fifth Wealth Quintile (%) | 4.58 | 20.91 | 0 | 100 | 189949 |

**List of countries included:** Angola, Burundi, Cameroon, Democratic Republic of the Congo, Benin, Ethiopia, Ghana, Guinea, Côte d’Ivoire, Kenya, Lesotho, Liberia, Madagascar, Malawi, Mali, Namibia, Niger, Nigeria, Rwanda, Senegal, South Africa, Zimbabwe, Eswatini, Togo, Uganda, Tanzania, Burkina Faso, Zambia

**Table S2:** Summary statistics for access sample of children aged 0–59 months.

|  | Mean | SD | Min. | Max. | N |
|---|---|---|---|---|---|
| **Outcomes** |  |  |  |  |  |
| Wasted (%) | 10.98 | 31.3 | 0 | 100 | 38985 |
| Stunted (%) | 41.58 | 48.7 | 0 | 100 | 38985 |
| **Main Explanatory Variables** |  |  |  |  |  |
| *SPEI-In Utero Quintile* |  |  |  |  |  |
| Driest (−4.74 ≤ spei_utero ≤ −0.93) (%) | 21.01 | 40.7 | 0 | 100 | 38985 |
| Second driest (−0.93 < spei_utero ≤ −0.26) (%) | 21.87 | 41.3 | 0 | 100 | 38985 |
| Reference (−0.26 < spei_utero ≤ 0.26) (%) | 22.27 | 41.6 | 0 | 100 | 38985 |
| Second wettest (0.26 < spei_utero ≤ 0.98) (%) | 19.88 | 39.9 | 0 | 100 | 38985 |
| Wettest (0.98 < spei_utero ≤ 3.21) (%) | 14.97 | 35.7 | 0 | 100 | 38985 |
| *Physical Access to Health Facility (minutes)* |  |  |  |  |  |
| Objective Travel time | 61.64 | 91.3 | 1 | 2217 | 38985 |
| Log objective travel | 3.59 | 1.05 | 0.69 | 7.7 | 38985 |
| *Local Contextual Characteristics (Robustness)* |  |  |  |  |  |
| Cropland share within 10 km (%) | 7.96 | 8.66 | 0 | 33.10 | 38985 |
| Sanitation access within 10 km (%) | 38.48 | 20.08 | 1.25 | 98.18 | 38985 |
| Night time lights within 10 km, any detectable light (%) | 13.52 | 34.19 | 0 | 100 | 38985 |
| **Control Variables** |  |  |  |  |  |
| *≤14 (%)* | 0.12 | 3.45 | 0 | 100 | 38985 |
| 15–17 (%) | 4.25 | 20.2 | 0 | 100 | 38985 |
| *18–19 (%)* | 7.87 | 26.9 | 0 | 100 | 38985 |
| 20–24 (%) | 26.27 | 44 | 0 | 100 | 38985 |
| 25–29 (%) | 25.21 | 43.4 | 0 | 100 | 38985 |
| 30–34 (%) | 18.9 | 39.2 | 0 | 100 | 38985 |
| 35–39 (%) | 11.83 | 32.3 | 0 | 100 | 38985 |
| 40+ (%) | 5.55 | 22.9 | 0 | 100 | 38985 |
| *Mother's Education* |  |  |  |  |  |
| No Education (%) | 51.12 | 49.9 | 0 | 100 | 38985 |
| Primary (%) | 35.66 | 46.9 | 0 | 100 | 38985 |
| Secondary or Higher (%) | 12.22 | 34.9 | 0 | 100 | 38985 |
| Male Household Head (%) | 83.16 | 37.4 | 0 | 100 | 38985 |
| Household Size | 6.9 | 3.31 | 2 | 30 | 38985 |
| No. of Children Born in Household | 4.28 | 2.48 | 1 | 18 | 38985 |
| *Household Wealth Quintile* |  |  |  |  |  |
| First Wealth Quintile (%) | 30.92 | 46.2 | 0 | 100 | 38985 |
| Second Wealth Quintile (%) | 26.64 | 44.2 | 0 | 100 | 38985 |
| Third Wealth Quintile (%) | 22.6 | 41.8 | 0 | 100 | 38985 |
| Fourth Wealth Quintile (%) | 14.79 | 35.5 | 0 | 100 | 38985 |
| Fifth Wealth Quintile (%) | 5.05 | 21.9 | 0 | 100 | 38985 |

**List of countries included:** Burundi, Benin, Ethiopia, Guinea, Malawi, Mali, Nigeria, South Africa, Uganda, Zambia

**Table S3:** Estimated associations of prenatal hydroclimatic conditions with child wasting.

| **Variable** | **All children (0–59 months)** | **0–12 months** | **13–36 months** | **>36 months** |
|---|---|---|---|---|
| **Prenatal SPEI quintile** |  |  |  |  |
| Driest quintile (Q1) | 0.00393 | 0.0243*** | 0.00105 | 0.00179 |
|  | (0.003) | (0.009) | (0.005) | (0.004) |
| Second driest quintile (Q2) | 0.000905 | 0.0149** | 0.0000365 | 0.00247 |
|  | (0.002) | (0.007) | (0.004) | (0.004) |
| Second wettest quintile (Q4) | 0.00208 | –0.00664 | –0.000829 | 0.00617 |
|  | (0.002) | (0.008) | (0.004) | (0.004) |
| Wettest quintile (Q5) | 0.000610 | –0.00942 | –0.00426 | 0.00727 |
|  | (0.003) | (0.010) | (0.005) | (0.005) |
| **Mother’s age** |  |  |  |  |
| 15–17 years | –0.00857 | –0.0154 | –0.0187 | 0.00336 |
|  | (0.020) | (0.046) | (0.036) | (0.024) |
| 18–19 years | –0.00777 | –0.00294 | –0.0173 | 0.00924 |
|  | (0.019) | (0.012) | (0.035) | (0.023) |
| 20–24 years | –0.0148 | –0.0225** | –0.0221 | 0.00198 |
|  | (0.019) | (0.010) | (0.035) | (0.023) |
| 25–29 years | –0.0104 | –0.0134 | –0.0147 | 0.00266 |
|  | (0.019) | (0.011) | (0.035) | (0.023) |
| 30–34 years | –0.00739 | 0.00497 | –0.0197 | 0.00395 |
|  | (0.019) | (0.012) | (0.035) | (0.023) |
| 35–39 years | 0.000337 | 0.0144 | –0.00786 | 0.0124 |
|  | (0.020) | (0.014) | (0.036) | (0.024) |
| ≥40 years | 0.00161 | 0.00188 | –0.00210 | 0.0190 |
|  | (0.020) | (0.017) | (0.036) | (0.024) |
| Male household head | –0.00123 | 0.00134 | –0.00489 | –0.000188 |
|  | (0.002) | (0.006) | (0.003) | (0.003) |
| Female child | –0.0155*** | –0.0204*** | –0.0211*** | –0.00401* |
|  | (0.001) | (0.004) | (0.002) | (0.002) |
| Household size | 0.000316 | –0.000580 | 0.00103** | 0.000636 |
|  | (0.000) | (0.001) | (0.000) | (0.000) |
| Number of Children in HH | 0.00000835 | 0.00214 | –0.000560 | –0.00200*** |
|  | (0.001) | (0.001) | (0.001) | (0.001) |
| **Mother’s education** |  |  |  |  |
| Primary | –0.00518** | –0.0119** | –0.00335 | –0.00300 |
|  | (0.002) | (0.006) | (0.003) | (0.003) |
| Secondary or higher | –0.0111*** | –0.0190** | –0.00997** | –0.00640 |
|  | (0.003) | (0.008) | (0.005) | (0.004) |
| **Household wealth quintile** |  |  |  |  |
| Second wealth quintile | –0.00214 | –0.00511 | –0.000649 | –0.000367 |
|  | (0.002) | (0.006) | (0.004) | (0.003) |
| Third wealth quintile | –0.00962*** | –0.0122* | –0.0111*** | –0.00501 |
|  | (0.002) | (0.007) | (0.004) | (0.003) |
| Fourth wealth quintile | –0.0131*** | –0.0122 | –0.0178*** | –0.00212 |
|  | (0.003) | (0.008) | (0.005) | (0.004) |
| Fifth wealth quintile | –0.0153*** | –0.0176 | –0.0290*** | 0.000903 |
|  | (0.004) | (0.012) | (0.007) | (0.006) |
| Observations | 189,949 | 43,138 | 78,364 | 61,710 |
| Joint p value for SPEI categories | 0.619 | 0.032 | 0.926 | 0.500 |

Notes: Coefficients from linear probability models. Prenatal hydroclimatic exposure is measured using quintiles of the in utero SPEI distribution, with quintile 3 as the reference category. Models adjust for maternal age, sex of household head, child sex, household size, number of children ever born, maternal education, and household wealth quintile, and include DHS cluster by wave fixed effects and country by birth month year fixed effects. Standard errors clustered at the DHS cluster level are shown in parentheses. \*p<0.10, \*\* p<0.05, \*\*\* p<0.01

**Table S4:** Estimated associations of prenatal hydroclimatic conditions with child stunting.

| **Variable** | **All children (0–59 months)** | **0–12 months** | **13–36 months** | **>36 months** |
|---|---|---|---|---|
| **Prenatal SPEI quintile** |  |  |  |  |
| Driest quintile (Q1) | –0.00395 | –0.00666 | 0.00719 | –0.00133 |
|  | (0.004) | (0.011) | (0.008) | (0.009) |
| Second driest quintile (Q2) | –0.000720 | –0.00304 | 0.0131** | –0.00934 |
|  | (0.004) | (0.008) | (0.006) | (0.007) |
| Second wettest quintile (Q4) | 0.00396 | –0.00805 | 0.0128** | –0.00210 |
|  | (0.004) | (0.009) | (0.006) | (0.008) |
| Wettest quintile (Q5) | 0.00520 | 0.00440 | 0.00224 | 0.00359 |
|  | (0.005) | (0.011) | (0.008) | (0.009) |
| **Mother’s age** |  |  |  |  |
| 15–17 years | –0.0372 | -0.0247 | –0.0275 | –0.0320 |
|  | (0.030) | (0.048) | (0.045) | (0.041) |
| 18–19 years | –0.0764*** | –0.0649*** | –0.0611 | –0.0666 |
|  | (0.029) | (0.014) | (0.045) | (0.041) |
| 20–24 years | –0.0918*** | –0.0866*** | –0.0788* | –0.0707* |
|  | (0.029) | (0.012) | (0.044) | (0.041) |
| 25–29 years | –0.106*** | –0.104*** | –0.0871* | –0.0838** |
|  | (0.029) | (0.013) | (0.045) | (0.041) |
| 30–34 years | –0.118*** | –0.0978*** | –0.105** | –0.101** |
|  | (0.029) | (0.014) | (0.045) | (0.041) |
| 35–39 years | –0.127*** | –0.101*** | –0.103** | –0.123*** |
|  | (0.030) | (0.016) | (0.045) | (0.042) |
| ≥40 years | –0.140*** | –0.0833*** | –0.135*** | –0.146*** |
|  | (0.030) | (0.019) | (0.046) | (0.042) |
| Male household head | –0.0121*** | –0.0188*** | –0.00992* | –0.00924 |
|  | (0.004) | (0.007) | (0.006) | (0.007) |
| Female child | –0.0518*** | –0.0629*** | –0.0718*** | –0.0235*** |
|  | (0.002) | (0.004) | (0.004) | (0.004) |
| Household size | 0.00203*** | –0.000165 | 0.00212*** | 0.00321*** |
|  | (0.000) | (0.001) | (0.001) | (0.001) |
| Number of Children in HH | 0.00371*** | 0.00305* | 0.00326** | 0.00349** |
|  | (0.001) | (0.002) | (0.001) | (0.001) |
| Primary | –0.0171*** | –0.0171** | –0.0174*** | –0.0167** |
|  | (0.004) | (0.007) | (0.006) | (0.007) |
| Secondary or higher | –0.0521*** | –0.0420*** | –0.0499*** | –0.0727*** |
|  | (0.005) | (0.010) | (0.008) | (0.010) |
| **Household wealth quintile** |  |  |  |  |
| Second wealth quintile | –0.0212*** | –0.0189*** | –0.0206*** | –0.0247*** |
|  | (0.003) | (0.006) | (0.006) | (0.006) |
| Third wealth quintile | –0.0346*** | –0.0229*** | –0.0361*** | –0.0460*** |
|  | (0.004) | (0.007) | (0.006) | (0.007) |
| Fourth wealth quintile | –0.0736*** | –0.0367*** | –0.0747*** | –0.0914*** |
|  | (0.005) | (0.008) | (0.007) | (0.008) |
| Fifth wealth quintile | –0.119*** | –0.0375*** | –0.126*** | –0.158*** |
|  | (0.007) | (0.014) | (0.012) | (0.013) |
| Observations | 189,949 | 43,138 | 78,364 | 61,710 |
| Joint p value for SPEI categories | 0.430 | 0.694 | 0.053 | 0.648 |

Notes: Coefficients from linear probability models. Prenatal hydroclimatic exposure is measured using quintiles of the in utero SPEI distribution, with quintile 3 as the reference category. Models adjust for maternal age, sex of household head, child sex, household size, number of children ever born, maternal education, and household wealth quintile, and include DHS cluster by wave fixed effects and country by birth month year fixed effects. Standard errors clustered at the DHS cluster level are shown in parentheses. \*p<0.10, \*\* p<0.05, \*\*\* p<0.01

**Table S5:** Interaction of prenatal hydroclimatic exposure with travel time to the nearest health facility.

| **Variable** | **Wasting (0–12 months)** | **Stunting (13–36 months)** |
|---|---|---|
| Driest quintile (Q1) | –0.0656 | –0.104* |
|  | (0.069) | (0.058) |
| Second driest quintile (Q2) | –0.261*** | 0.0114 |
|  | (0.058) | (0.049) |
| Second wettest quintile (Q4) | –0.116** | 0.00619 |
|  | (0.057) | (0.051) |
| Wettest quintile (Q5) | –0.116* | –0.0446 |
|  | (0.065) | (0.064) |
| Driest quintile × ln(travel time) | 0.0272* | 0.0336** |
|  | (0.015) | (0.015) |
| Second driest quintile × ln(travel time) | 0.0705*** | –0.00363 |
|  | (0.015) | (0.013) |
| Second wettest quintile × ln(travel time) | 0.0304** | –0.000621 |
|  | (0.015) | (0.013) |
| Wettest quintile × ln(travel time) | 0.0250 | 0.00748 |
|  | (0.016) | (0.017) |
| 15–17 years | -0.0247 | –0.161 |
|  | (0.048) | (0.129) |
| 18–19 years | 0.0451* | –0.218* |
|  | (0.024) | (0.126) |
| 20–24 years | 0.0192 | –0.231* |
|  | (0.021) | (0.125) |
| 25–29 years | 0.0390* | –0.232* |
|  | (0.022) | (0.126) |
| 30–34 years | 0.0408 | –0.249** |
|  | (0.026) | (0.126) |
| 35–39 years | 0.0539* | –0.244* |
|  | (0.030) | (0.126) |
| ≥40 years | 0.0585* | –0.270** |
|  | (0.034) | (0.127) |
| Male household head | –0.0168 | –0.00663 |
|  | (0.014) | (0.013) |
| Female child | –0.0223*** | –0.0659*** |
|  | (0.008) | (0.009) |
| Household size | –0.000487 | 0.00644*** |
|  | (0.002) | (0.002) |
| Number of children in household | –0.000590 | –0.000696 |
|  | (0.003) | (0.003) |
| Maternal education |  |  |
| Primary | –0.0125 | –0.0112 |
|  | (0.012) | (0.012) |
| Secondary or higher | –0.0178 | –0.0428** |
|  | (0.015) | (0.018) |
| Second wealth quintile | –0.0105 | –0.0149 |
|  | (0.012) | (0.013) |
| Third wealth quintile | –0.0184 | –0.0732*** |
|  | (0.013) | (0.015) |
| Fourth wealth quintile | –0.00204 | –0.132*** |
|  | (0.017) | (0.019) |
| Fifth wealth quintile | –0.0306 | –0.165*** |
|  | (0.023) | (0.026) |
| Observations | 7,253 | 14,607 |
| Joint test of interactions, p | 0.0003 | 0.086 |
| Equal slopes, driest vs wettest quintile, p | 0.91 | 0.17 |

Notes: Coefficients from linear probability models estimating interactions between prenatal hydroclimatic exposure and logged travel time to the nearest health facility. Prenatal hydroclimatic exposure is measured using quintiles of the in utero SPEI distribution, with quintile 3 as the reference category. The reference categories for mother’s age, education, and household wealth are ≤14 years, no education, and the first wealth quintile, respectively. Models adjust for maternal age, sex of household head, child sex, household size, number of children ever born, maternal education, and household wealth quintile, and include DHS cluster by wave fixed effects and country by birth month year fixed effects. Because travel time is constant within DHS clusters, its main effect is absorbed by cluster fixed effects and is not separately identified. Standard errors clustered at the DHS cluster level are shown in parentheses. \* p<0·10, \*\* p<0·05, \*\*\* p<0·01.

**Table S6:** Estimated associations of prenatal hydroclimatic conditions with child wasting in the restricted access subsample.

| **Variable** | **All children<br>(0–59 months)** | **0–12<br>months** | **13–36<br>months** | **>36<br>months** |
|---|---|---|---|---|
| **Prenatal SPEI quintile** |  |  |  |  |
| Driest quintile (Q1) | 0.00382 | 0.0318* | –0.00574 | 0.00243 |
|  | (0.005) | (0.019) | (0.010) | (0.009) |
| Second driest quintile (Q2) | –0.00198 | 0.0197* | –0.00849 | 0.0114 |
|  | (0.004) | (0.011) | (0.008) | (0.007) |
| Second wettest quintile (Q4) | –0.00660 | –0.00124 | –0.0120 | –0.0000710 |
|  | (0.005) | (0.016) | (0.008) | (0.007) |
| Wettest quintile (Q5) | –0.00443 | –0.0164 | –0.0152 | 0.00653 |
|  | (0.006) | (0.023) | (0.011) | (0.009) |
| **Mother’s age** |  |  |  |  |
| 15–17 years | –0.0301 | –0.0149 | 0.0256 | –0.0104 |
|  | (0.045) | (0.048) | (0.084) | (0.068) |
| 18–19 years | –0.0216 | 0.0317 | 0.0291 | –0.00396 |
|  | (0.044) | (0.024) | (0.083) | (0.067) |
| 20–24 years | –0.0250 | 0.00894 | 0.0232 | 0.0101 |
|  | (0.044) | (0.021) | (0.082) | (0.067) |
| 25–29 years | –0.0230 | 0.0306 | 0.0309 | 0.00331 |
|  | (0.044) | (0.022) | (0.082) | (0.067) |
| 30–34 years | –0.0141 | 0.0342 | 0.0439 | 0.0131 |
|  | (0.044) | (0.025) | (0.082) | (0.068) |
| 35–39 years | –0.00394 | 0.0499* | 0.0621 | 0.0208 |
|  | (0.044) | (0.029) | (0.083) | (0.068) |
| ≥40 years | –0.00794 | 0.0531 | 0.0452 | 0.0237 |
|  | (0.044) | (0.034) | (0.083) | (0.069) |
| Male household head | 0.000491 | –0.0160 | 0.00720 | –0.00324 |
|  | (0.004) | (0.013) | (0.007) | (0.006) |
| Female child | –0.0140*** | –0.0230*** | –0.0199*** | –0.00381 |
|  | (0.003) | (0.008) | (0.005) | (0.004) |
| Household size | –0.000587 | –0.0000493 | –0.000264 | –0.000292 |
|  | (0.001) | (0.002) | (0.001) | (0.001) |
| Number of children in household | –0.00114 | –0.00191 | –0.00331* | –0.00251* |
|  | (0.001) | (0.003) | (0.002) | (0.002) |
| **Mother’s education** |  |  |  |  |
| Primary | –0.00222 | –0.00856 | –0.00170 | 0.000981 |
|  | (0.004) | (0.012) | (0.007) | (0.006) |
| Secondary or higher | –0.00428 | –0.0201 | 0.00164 | 0.00291 |
|  | (0.006) | (0.015) | (0.009) | (0.008) |
| **Household wealth quintile** |  |  |  |  |
| Second wealth quintile | –0.00860** | –0.0142 | –0.0156** | –0.00200 |
|  | (0.004) | (0.012) | (0.007) | (0.006) |
| Third wealth quintile | –0.0147*** | –0.0207 | –0.0233*** | –0.00761 |
|  | (0.005) | (0.013) | (0.008) | (0.007) |
| Fourth wealth quintile | –0.0167*** | –0.00463 | –0.0251*** | –0.0154* |
|  | (0.005) | (0.016) | (0.009) | (0.008) |
| Fifth wealth quintile | –0.0190** | –0.0374* | –0.0247* | –0.0117 |
|  | (0.008) | (0.022) | (0.013) | (0.011) |
| Observations | 38,985 | 7,253 | 15,218 | 14,101 |

Notes: Coefficients from linear probability models. Prenatal hydroclimatic exposure is measured using quintiles of the in utero SPEI distribution, with quintile 3 as the reference category. Models adjust for maternal age, sex of household head, child sex, household size, number of children ever born, maternal education, and household wealth quintile, and include DHS cluster by wave fixed effects and country by birth month year fixed effects. Standard errors clustered at the DHS cluster level are shown in parentheses. \* p<0.10, \*\* p<0.05, \*\*\* p<0.01

**Table S7:** Estimated associations of prenatal hydroclimatic conditions with child stunting in the restricted access subsample.

| **Variable** | **All children (0–59 months)** | **0–12 months** | **13–36 months** | **>36 months** |
|---|---|---|---|---|
| **Prenatal SPEI quintile** |  |  |  |  |
| Driest quintile (Q1) | 0.00377 | 0.0143 | 0.0347 | –0.000582 |
|  | (0.009) | (0.018) | (0.024) | (0.018) |
| Second driest quintile (Q2) | –0.00562 | –0.00521 | 0.0241 | –0.0184 |
|  | (0.008) | (0.014) | (0.019) | (0.015) |
| Second wettest quintile (Q4) | 0.0112 | 0.00771 | 0.0213 | 0.0128 |
|  | (0.008) | (0.014) | (0.020) | (0.015) |
| Wettest quintile (Q5) | 0.00661 | –0.0111 | 0.0306 | –0.00158 |
|  | (0.010) | (0.019) | (0.027) | (0.019) |
| **Mother’s age** |  |  |  |  |
| 15–17 years | –0.150** | -0.0213 | –0.144 | –0.0874 |
|  | (0.070) | (0.034) | (0.120) | (0.089) |
| 18–19 years | –0.207*** | –0.0528 | –0.206* | –0.154* |
|  | (0.069) | (0.034) | (0.117) | (0.089) |
| 20–24 years | –0.220*** | –0.0793*** | –0.223* | –0.159* |
|  | (0.069) | (0.030) | (0.116) | (0.088) |
| 25–29 years | –0.234*** | –0.0973*** | –0.225* | –0.165* |
|  | (0.070) | (0.031) | (0.117) | (0.088) |
| 30–34 years | –0.244*** | –0.0956*** | –0.231** | –0.188** |
|  | (0.070) | (0.034) | (0.117) | (0.088) |
| 35–39 years | –0.245*** | –0.0559 | –0.228* | –0.206** |
|  | (0.070) | (0.039) | (0.117) | (0.090) |
| ≥40 years | –0.251*** | –0.00901 | –0.257** | –0.224** |
|  | (0.071) | (0.044) | (0.119) | (0.092) |
| Male household head | –0.00413 | –0.0116 | –0.00589 | 0.00935 |
|  | (0.008) | (0.016) | (0.012) | (0.013) |
| Female child | –0.0524*** | –0.0785*** | –0.0657*** | –0.0325*** |
|  | (0.005) | (0.010) | (0.009) | (0.009) |
| Household size | 0.00438*** | 0.000175 | 0.00643*** | 0.00214 |
|  | (0.001) | (0.002) | (0.002) | (0.002) |
| Number of children in household | 0.00175 | –0.00270 | –0.00208 | 0.00646** |
|  | (0.002) | (0.004) | (0.003) | (0.003) |
| **Mother’s education** |  |  |  |  |
| Primary | –0.0154** | –0.0166 | –0.0168 | –0.0131 |
|  | (0.007) | (0.015) | (0.012) | (0.013) |
| Secondary or higher | –0.0426*** | –0.0319 | –0.0478*** | –0.0620*** |
|  | (0.010) | (0.020) | (0.017) | (0.019) |
| **Household wealth quintile** |  |  |  |  |
| Second wealth quintile | –0.0267*** | –0.0173 | –0.0190 | –0.0401*** |
|  | (0.008) | (0.016) | (0.013) | (0.013) |
| Third wealth quintile | –0.0608*** | –0.0471*** | –0.0697*** | –0.0697*** |
|  | (0.009) | (0.017) | (0.014) | (0.015) |
| Fourth wealth quintile | –0.117*** | –0.0886*** | –0.122*** | –0.124*** |
|  | (0.010) | (0.021) | (0.018) | (0.018) |
| Fifth wealth quintile | –0.166*** | –0.0649** | –0.159*** | –0.208*** |
|  | (0.015) | (0.032) | (0.026) | (0.026) |
| Observations | 38,985 | 7,618 | 14,605 | 14,167 |

Notes: Coefficients from linear probability models. Prenatal hydroclimatic exposure is measured using quintiles of the in utero SPEI distribution, with quintile 3 as the reference category. Models adjust for maternal age, sex of household head, child sex, household size, number of children ever born, maternal education, and household wealth quintile, and include DHS cluster by wave fixed effects and country by birth month year fixed effects. Standard errors clustered at the DHS cluster level are shown in parentheses. \* p<0.10, \*\* p<0.05, \*\*\* p<0.01

**Table S8:** Interaction models with additional controls for crop share, sanitation access and nighttime light.

| **Variable** | **Wasting<br>(0–12 months)** | **Stunting<br>(13–36 months)** |
|---|---|---|
| **Prenatal SPEI quintile** |  |  |
| Driest quintile (Q1) | –0.0718 | –0.137* |
|  | (0.100) | (0.083) |
| Second driest quintile (Q2) | –0.314*** | –0.0569 |
|  | (0.082) | (0.075) |
| Second wettest quintile (Q4) | –0.140 | –0.0454 |
|  | (0.088) | (0.074) |
| Wettest quintile (Q5) | –0.130 | –0.120 |
|  | (0.113) | (0.087) |
| **Prenatal SPEI quintile × ln(travel time)** |  |  |
| Driest quintile × ln(travel time) | 0.0277* | 0.0379** |
|  | (0.016) | (0.016) |
| Second driest quintile × ln(travel time) | 0.0776*** | 0.00422 |
|  | (0.016) | (0.014) |
| Second wettest quintile × ln(travel time) | 0.0327** | 0.00655 |
|  | (0.016) | (0.014) |
| Wettest quintile × ln(travel time) | 0.0275 | 0.0153 |
|  | (0.019) | (0.017) |
| **Additional local factors** |  |  |
| Cropland share | 3.680 | 0.799 |
|  | (3.436) | (1.498) |
| Improved sanitation access | 0.0236 | –0.00174 |
|  | (0.047) | (0.016) |
| Nighttime light (any) | –0.0174 | 0.115 |
|  | (0.093) | (0.102) |
| **Prenatal SPEI quintile × cropland share** |  |  |
| Driest quintile × cropland share | 0.126 | 0.137 |
|  | (0.206) | (0.194) |
| Second driest quintile × cropland share | 0.386** | 0.0893 |
|  | (0.167) | (0.158) |
| Second wettest quintile × cropland share | 0.145 | 0.407** |
|  | (0.189) | (0.175) |
| Wettest quintile × cropland share | 0.101 | 0.120 |
|  | (0.250) | (0.212) |
| **Prenatal SPEI quintile × sanitation access** |  |  |
| Driest quintile × sanitation access | –0.000211 | 0.000221 |
|  | (0.001) | (0.001) |
| Second driest quintile × sanitation access | –0.000120 | 0.000827 |
|  | (0.001) | (0.001) |
| Second wettest quintile × sanitation access | –0.0000780 | –0.000103 |
|  | (0.001) | (0.001) |
| Wettest quintile × sanitation access | –0.0000497 | 0.00114 |
|  | (0.001) | (0.001) |
| **Prenatal SPEI quintile × nighttime light** |  |  |
| Driest quintile × nighttime light | 0.00958 | –0.0105 |
|  | (0.051) | (0.041) |
| Second driest quintile × nighttime light | 0.00166 | –0.00168 |
|  | (0.045) | (0.040) |
| Second wettest quintile × nighttime light | 0.0596 | –0.0136 |
|  | (0.046) | (0.044) |
| Wettest quintile × nighttime light | 0.00464 | –0.0139 |
|  | (0.049) | (0.051) |
| **Mother’s age** |  |  |
| 15–17 years | -0.127 | –0.164 |
|  | (0.141) | (0.130) |
| 18–19 years | 0.0448* | –0.222* |
|  | (0.024) | (0.127) |
| 20–24 years | 0.0176 | –0.235* |
|  | (0.021) | (0.126) |
| 25–29 years | 0.0379* | –0.236* |
|  | (0.022) | (0.127) |
| 30–34 years | 0.0411 | –0.253** |
|  | (0.025) | (0.127) |
| 35–39 years | 0.0532* | –0.248* |
|  | (0.029) | (0.127) |
| ≥40 years | 0.0572* | –0.274** |
|  | (0.034) | (0.128) |
| Male household head | –0.0165 | –0.00654 |
|  | (0.014) | (0.013) |
| Female child | –0.0226*** | –0.0654*** |
|  | (0.008) | (0.009) |
| Household size | –0.000605 | 0.00641*** |
|  | (0.002) | (0.002) |
| Number of children in household | –0.000639 | –0.000662 |
|  | (0.003) | (0.003) |
| **Maternal education** |  |  |
| Primary | –0.0120 | –0.0114 |
|  | (0.012) | (0.012) |
| Secondary or higher | –0.0173 | –0.0424** |
|  | (0.015) | (0.018) |
| **Household wealth quintile** |  |  |
| Second wealth quintile | –0.0101 | –0.0144 |
|  | (0.012) | (0.013) |
| Third wealth quintile | –0.0183 | –0.0727*** |
|  | (0.013) | (0.015) |
| Fourth wealth quintile | –0.00143 | –0.132*** |
|  | (0.017) | (0.019) |
| Fifth wealth quintile | –0.0320 | –0.165*** |
|  | (0.022) | (0.026) |
| Observations | 7,251 | 14,604 |
| Joint test, travel time interactions, p | 0.0001 | 0.09 |
| Joint test, nighttime light interactions, p | 0.69 | 0.99 |
| Equal slopes, driest vs wettest quintile, p | 0.99 | 0.25 |

Notes: Coefficients from linear probability models estimating interactions between prenatal hydroclimatic exposure and logged travel time to the nearest health facility, with additional interactions for local crop share and sanitation access and nighttime light. Cropland share is measured as a proportion (0 to 1) and sanitation access in percent. Nighttime light is an indicator for any detectable light in the year preceding the child’s year of birth, used as a proxy for local economic activity. Data sources and construction are described in appendix section A2. Prenatal hydroclimatic exposure is measured using quintiles of the in utero SPEI distribution, with quintile 3 as the reference category. Models adjust for maternal age, sex of household head, child sex, household size, number of children ever born, maternal education, and household wealth quintile, and include DHS cluster by wave fixed effects and country by birth month year fixed effects. Because travel time is constant within DHS clusters, its main effect is absorbed by cluster fixed effects and is not separately identified. Crop-share data are available for 2003, 2007, 2011, 2015, and 2019; WASH data are available annually from 2000 to 2017. Standard errors clustered at the DHS cluster level are shown in parentheses.

**Table S9:** Estimated associations of prenatal hydroclimatic conditions with severe child wasting.

| **Variable** | **All children (0–59 months)** | **0–12 months** | **13–36 months** | **>36 months** |
|---|---|---|---|---|
| **Prenatal SPEI quintile** |  |  |  |  |
| Driest quintile (Q1) | 0.00427** | 0.0145** | 0.00145 | 0.00235 |
|  | (0.002) | (0.006) | (0.003) | (0.003) |
| Second driest quintile (Q2) | 0.00300** | 0.0106** | 0.000652 | 0.00270 |
|  | (0.002) | (0.005) | (0.003) | (0.002) |
| Second wettest quintile (Q4) | 0.00293 | 0.00721 | 0.00000366 | 0.00112 |
|  | (0.003) | (0.005) | (0.003) | (0.002) |
| Wettest quintile (Q5) | 0.00261 | 0.000226 | 0.00128 | 0.00270 |
|  | (0.002) | (0.007) | (0.003) | (0.003) |
| **Mother’s age** |  |  |  |  |
| 18–19 years | -0.00654 | 0.00274 | -0.0249 | 0.00403 |
|  | (0.013) | (0.008) | (0.028) | (0.012) |
| 20–24 years | -0.0126 | -0.0157** | -0.0310 | 0.00252 |
|  | (0.012) | (0.007) | (0.028) | (0.012) |
| 25–29 years | -0.0118 | -0.0132* | -0.0278 | 0.000654 |
|  | (0.013) | (0.008) | (0.028) | (0.012) |
| 30–34 years | -0.0107 | -0.000661 | -0.0329 | 0.00161 |
|  | (0.013) | (0.008) | (0.028) | (0.012) |
| 35–39 years | -0.00616 | 0.00464 | -0.0275 | 0.00512 |
|  | (0.013) | (0.010) | (0.028) | (0.013) |
| ≥40 years | -0.00677 | -0.00280 | -0.0264 | 0.00832 |
|  | (0.013) | (0.011) | (0.028) | (0.013) |
| Male household head | -0.000867 | -0.00634* | -0.000640 | -0.000369 |
|  | (0.001) | (0.004) | (0.002) | (0.002) |
| Female child | -0.00806*** | -0.0119*** | -0.00805*** | -0.00510*** |
|  | (0.001) | (0.003) | (0.002) | (0.001) |
| Household size | 0.000101 | 0.0000113 | 0.000297 | 0.000335 |
|  | (0.000) | (0.000) | (0.000) | (0.000) |
| Number of Children in HH | 0.000690** | 0.00178* | 0.000814 | -0.000237 |
|  | (0.000) | (0.001) | (0.001) | (0.000) |
| **Mother’s education** |  |  |  |  |
| Primary | -0.00312** | -0.00243 | -0.00421** | -0.000626 |
|  | (0.001) | (0.004) | (0.002) | (0.002) |
| Secondary or higher | -0.00573*** | -0.00627 | -0.00403 | -0.00416* |
|  | (0.002) | (0.005) | (0.003) | (0.002) |
| **Household wealth quintile** |  |  |  |  |
| Second wealth quintile | -0.000890 | -0.00185 | -0.000762 | 0.000547 |
|  | (0.001) | (0.004) | (0.002) | (0.002) |
| Third wealth quintile | -0.00310** | -0.00325 | -0.00407 | -0.00187 |
|  | (0.002) | (0.004) | (0.002) | (0.002) |
| Fourth wealth quintile | -0.00449** | -0.00938* | -0.00356 | -0.00144 |
|  | (0.002) | (0.005) | (0.003) | (0.002) |
| Fifth wealth quintile | -0.00280 | -0.0118 | -0.00397 | 0.00413 |
|  | (0.003) | (0.008) | (0.004) | (0.004) |
| Observations | 189,949 | 43,138 | 78,364 | 61,710 |

Notes: Coefficients from linear probability models. Severe wasting is defined as a weight for height z score below −3. Prenatal hydroclimatic exposure is measured using quintiles of the in utero SPEI distribution, with quintile 3 as the reference category. Models adjust for mother’s age, sex of household head, child sex, household size, number of children ever born, mother’s education, and household wealth quintile, and include DHS cluster by wave fixed effects and country by birth month year fixed effects. Standard errors clustered at the DHS cluster level are shown in parentheses. \* p<0·10, \*\* p<0·05, \*\*\* p<0·01.

**Table S10:**
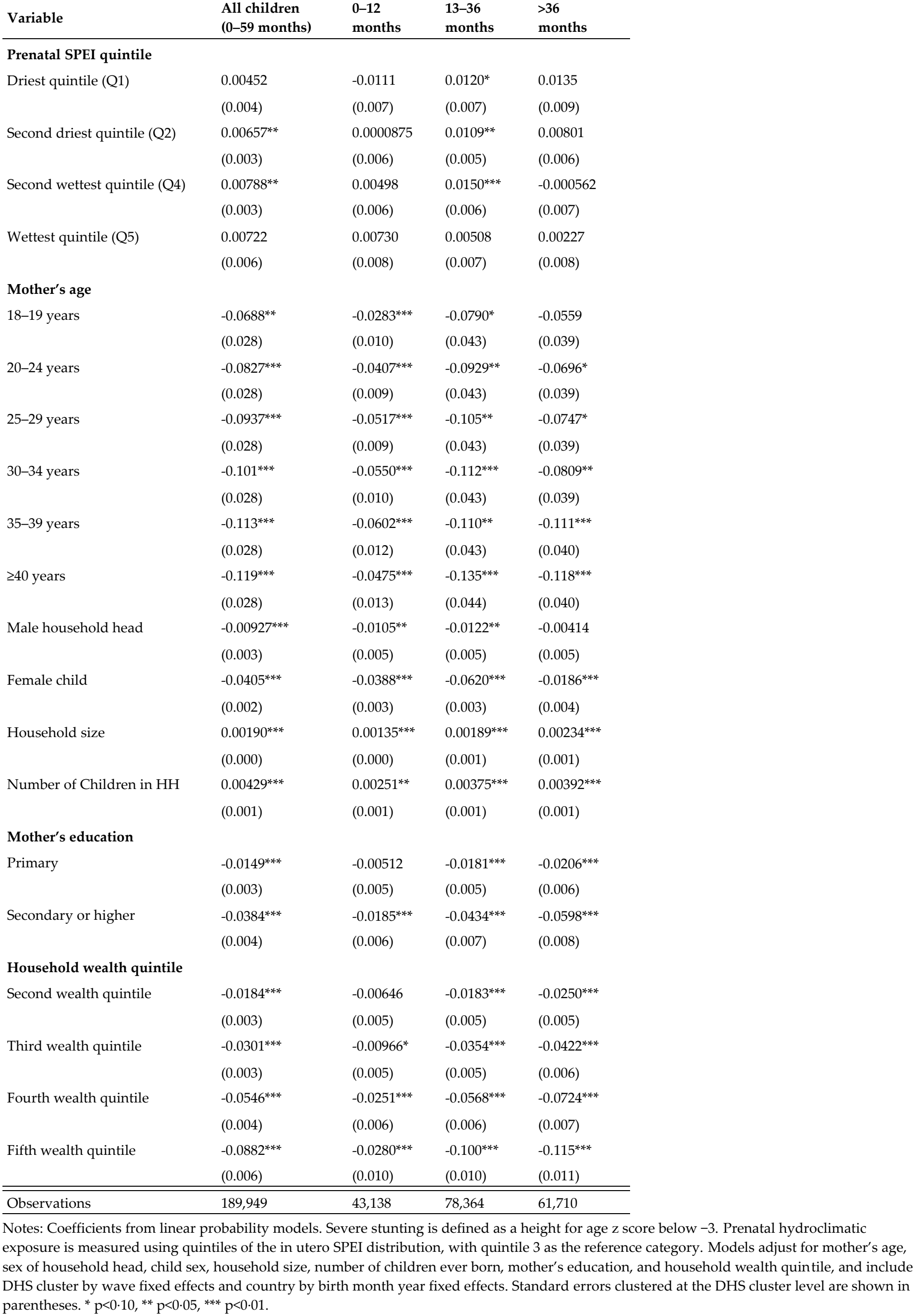
Estimated associations of prenatal hydroclimatic conditions with severe child stunting.

| **Variable** | **All children (0–59 months)** | **0–12 months** | **13–36 months** | **>36 months** |
|---|---|---|---|---|
| **Prenatal SPEI quintile** |  |  |  |  |
| Driest quintile (Q1) | 0.00452 | -0.0111 | 0.0120* | 0.0135 |
|  | (0.004) | (0.007) | (0.007) | (0.009) |
| Second driest quintile (Q2) | 0.00657** | 0.0000875 | 0.0109** | 0.00801 |
|  | (0.003) | (0.006) | (0.005) | (0.006) |
| Second wettest quintile (Q4) | 0.00788** | 0.00498 | 0.0150*** | -0.000562 |
|  | (0.003) | (0.006) | (0.006) | (0.007) |
| Wettest quintile (Q5) | 0.00722 | 0.00730 | 0.00508 | 0.00227 |
|  | (0.006) | (0.008) | (0.007) | (0.008) |
| **Mother’s age** |  |  |  |  |
| 18–19 years | -0.0688** | -0.0283*** | -0.0790* | -0.0559 |
|  | (0.028) | (0.010) | (0.043) | (0.039) |
| 20–24 years | -0.0827*** | -0.0407*** | -0.0929** | -0.0696* |
|  | (0.028) | (0.009) | (0.043) | (0.039) |
| 25–29 years | -0.0937*** | -0.0517*** | -0.105** | -0.0747* |
|  | (0.028) | (0.009) | (0.043) | (0.039) |
| 30–34 years | -0.101*** | -0.0550*** | -0.112*** | -0.0809** |
|  | (0.028) | (0.010) | (0.043) | (0.039) |
| 35–39 years | -0.113*** | -0.0602*** | -0.110** | -0.111*** |
|  | (0.028) | (0.012) | (0.043) | (0.040) |
| ≥40 years | -0.119*** | -0.0475*** | -0.135*** | -0.118*** |
|  | (0.028) | (0.013) | (0.044) | (0.040) |
| Male household head | -0.00927*** | -0.0105** | -0.0122** | -0.00414 |
|  | (0.003) | (0.005) | (0.005) | (0.005) |
| Female child | -0.0405*** | -0.0388*** | -0.0620*** | -0.0186*** |
|  | (0.002) | (0.003) | (0.003) | (0.004) |
| Household size | 0.00190*** | 0.00135*** | 0.00189*** | 0.00234*** |
|  | (0.000) | (0.000) | (0.001) | (0.001) |
| Number of Children in HH | 0.00429*** | 0.00251** | 0.00375*** | 0.00392*** |
|  | (0.001) | (0.001) | (0.001) | (0.001) |
| **Mother’s education** |  |  |  |  |
| Primary | -0.0149*** | -0.00512 | -0.0181*** | -0.0206*** |
|  | (0.003) | (0.005) | (0.005) | (0.006) |
| Secondary or higher | -0.0384*** | -0.0185*** | -0.0434*** | -0.0598*** |
|  | (0.004) | (0.006) | (0.007) | (0.008) |
| **Household wealth quintile** |  |  |  |  |
| Second wealth quintile | -0.0184*** | -0.00646 | -0.0183*** | -0.0250*** |
|  | (0.003) | (0.005) | (0.005) | (0.005) |
| Third wealth quintile | -0.0301*** | -0.00966* | -0.0354*** | -0.0422*** |
|  | (0.003) | (0.005) | (0.005) | (0.006) |
| Fourth wealth quintile | -0.0546*** | -0.0251*** | -0.0568*** | -0.0724*** |
|  | (0.004) | (0.006) | (0.006) | (0.007) |
| Fifth wealth quintile | -0.0882*** | -0.0280*** | -0.100*** | -0.115*** |
|  | (0.006) | (0.010) | (0.010) | (0.011) |
| Observations | 189,949 | 43,138 | 78,364 | 61,710 |

Notes: Coefficients from linear probability models. Severe stunting is defined as a height for age z score below −3. Prenatal hydroclimatic exposure is measured using quintiles of the in utero SPEI distribution, with quintile 3 as the reference category. Models adjust for mother’s age, sex of household head, child sex, household size, number of children ever born, mother’s education, and household wealth quintile, and include DHS cluster by wave fixed effects and country by birth month year fixed effects. Standard errors clustered at the DHS cluster level are shown in parentheses. \* p<0·10, \*\* p<0·05, \*\*\* p<0·01.

**Table S11:** Estimated associations between prenatal hydroclimatic conditions and child wasting without covariate adjustment.

| **Variable** | **All children (0–59 months)** | **0–12 months** | **13–36 months** | **>36 months** |
|---|---|---|---|---|
| **Prenatal SPEI quintile** |  |  |  |  |
| Driest quintile (Q1) | 0.00249 | 0.0194** | -0.000597 | -0.000442 |
|  | (0.003) | (0.008) | (0.005) | (0.004) |
| Second driest quintile (Q2) | -0.000547 | 0.0119* | -0.000971 | 0.00156 |
|  | (0.002) | (0.007) | (0.004) | (0.003) |
| Second wettest quintile (Q4) | 0.000615 | -0.0106 | -0.00210 | 0.00454 |
|  | (0.002) | (0.007) | (0.004) | (0.004) |
| Wettest quintile (Q5) | 0.000161 | -0.0123 | -0.00279 | 0.00594 |
|  | (0.003) | (0.010) | (0.005) | (0.004) |
|  | 210,965 | 48,275 | 86,763 | 68,494 |

Coefficients from linear probability models estimating associations between prenatal hydroclimatic conditions and the probability of wasting. Prenatal hydroclimatic exposure is measured using quintiles of the in utero SPEI distribution, with quintile 3 as the reference category. Quintile 1 represents the driest conditions, quintile 2 the second driest conditions, quintile 4 the second wettest conditions, and quintile 5 the wettest conditions in the observed prenatal SPEI distribution. Estimates are shown for all children aged 0–59 months and separately for children aged 0–12 months, 13–36 months, and older than 36 months. Models do not include individual or household covariates but retain the same fixed effects as the baseline specification. Standard errors clustered at the DHS cluster level are shown in parentheses. \* p<0·10, \*\* p<0·05, \*\*\* p<0·01.

**Table S12:** Estimated associations between prenatal hydroclimatic conditions and child stunting without covariate adjustment.

| **Variable** | **All children (0–59 months)** | **0–12 months** | **13–36 months** | **>36 months** |
|---|---|---|---|---|
| **Prenatal SPEI quintile** |  |  |  |  |
| Driest quintile (Q1) | -0.00235 | -0.00686 | 0.00684 | -0.00105 |
|  | (0.004) | (0.010) | (0.007) | (0.008) |
| Second driest quintile (Q2) | 0.000109 | 0.00115 | 0.0122** | -0.00622 |
|  | (0.004) | (0.008) | (0.006) | (0.007) |
| Second wettest quintile (Q4) | 0.00326 | -0.00621 | 0.0132** | -0.00166 |
|  | (0.004) | (0.008) | (0.006) | (0.007) |
| Wettest quintile (Q5) | 0.00561 | 0.00399 | 0.00276 | 0.00851 |
|  | (0.004) | (0.011) | (0.008) | (0.009) |
|  | 210,965 | 48,275 | 86,763 | 70,006 |

Notes: Coefficients from linear probability models estimating associations between prenatal hydroclimatic conditions and the probability of stunting. Prenatal hydroclimatic exposure is measured using quintiles of the in utero SPEI distribution, with quintile 3 as the reference category. Quintile 1 represents the driest conditions, quintile 2 the second driest conditions, quintile 4 the second wettest conditions, and quintile 5 the wettest conditions in the observed prenatal SPEI distribution. Estimates are shown for all children aged 0–59 months and separately for children aged 0–12 months, 13–36 months, and older than 36 months. Models do not include individual or household covariates but retain the same fixed effects as the baseline specification. Standard errors clustered at the DHS cluster level are shown in parentheses. \* p<0·10, \*\* p<0·05, \*\*\* p<0·01.

**Table S13:** Estimated associations of prenatal hydroclimatic conditions with child wasting and stunting with and without adjustment for postnatal hydroclimatic conditions.

| **Variable** | **Wasting<br>(0–12 months)** | **Wasting<br>(0–12 months)** | **Stunting<br>(13–36 months)** | **Stunting<br>(13–36 months)** |
|---|---|---|---|---|
| **Prenatal SPEI quintile** |  |  |  |  |
| Driest quintile (Q1) | 0.0266*** | 0.0246** | 0.00758 | 0.00619 |
|  | (0.010) | (0.010) | (0.008) | (0.008) |
| Second driest quintile (Q2) | 0.0169** | 0.0159** | 0.0128** | 0.0119* |
|  | (0.008) | (0.008) | (0.006) | (0.006) |
| Second wettest quintile (Q4) | –0.00705 | –0.00597 | 0.0127** | 0.0131** |
|  | (0.008) | (0.008) | (0.006) | (0.006) |
| Wettest quintile (Q5) | –0.0104 | –0.00631 | 0.00294 | 0.00359 |
|  | (0.011) | (0.012) | (0.008) | (0.008) |
| **Postnatal SPEI quintile** |  |  |  |  |
| Driest quintile (Q1) |  | –0.00820 |  | –0.0100 |
|  |  | (0.011) |  | (0.008) |
| Second driest quintile (Q2) |  | –0.00315 |  | –0.0103 |
|  |  | (0.009) |  | (0.007) |
| Second wettest quintile (Q4) |  | –0.00491 |  | –0.00188 |
|  |  | (0.008) |  | (0.007) |
| Wettest quintile (Q5) |  | 0.0140 |  | 0.000147 |
|  |  | (0.011) |  | (0.009) |
| Covariates | Yes | Yes | Yes | Yes |
| Observations | 39,632 | 39,632 | 78,364 | 78,364 |

Notes: Coefficients from linear probability models. Columns (1) and (3) reproduce the baseline specification in the same samples as columns (2) and (4). Postnatal hydroclimatic conditions were measured as SPEI between birth and interview for children aged 0 to 12 months and as SPEI over the first year of life for children aged 13 to 36 months, each categorised into quintiles with quintile 3 as reference. Children interviewed in their month of birth were excluded from the wasting sample because no postnatal period was observed. Prenatal hydroclimatic exposure is measured using quintiles of the in utero SPEI distribution, with quintile 3 as the reference category. Models adjust for maternal age, sex of household head, child sex, household size, number of children ever born, maternal education, and household wealth quintile, and include DHS cluster by wave fixed effects and country by birth month year fixed effects. Standard errors clustered at the DHS cluster level are shown in parentheses. \* p<0·10, \*\* p<0·05, \*\*\* p<0·01

